# The *Aedes*-borne Diseases Vulnerability Indicator (AVI): an operational framework for multidimensional vulnerability assessment in Latin America, the Caribbean and Colombia

**DOI:** 10.64898/2026.12.19.26370963

**Authors:** Juan D. Umaña-Caro, Adriana Lucía Tibaduiza-Torres, Miller Díaz-Valderrama, Juan F. Montenegro-Torres, Diego Irreño, Sandra Martínez-Cabezas, Thomas Zoller, Mauricio Santos-Vega

**Author notes:** Corresponding author* Juan D. Umaña-Caro, MSc, Grupo Biología Matemática y Computacional (BIOMAC) Universidad de los Andes Bogotá, 111711 Colombia, – 2761. These authors contributed equally (Juan D. Umaña-Caro, Adriana Lucía Tibaduiza-Torres).

## Abstract

Vulnerability assessments of climate-sensitive infectious diseases require integrating environmental, sociodemographic, and health-system conditions with contextual and spatiotemporal variation. We developed the *Aedes*-borne vulnerability indicator (AVI) using the methodology for constructing composite indicators of the Organization for Economic Co-operation and Development (OECD) and the Joint Research Centre (JRC). AVI integrates hazard, exposure, sensitivity, and health system lack of resilience (LoR) dimensions for 22 countries in Latin American and Caribbean (LAC) during 2000-2024, and 31 Colombian departments during 2010-2023. Hazard and exposure represent the climatic suitability in the areas where the population lives, captured by the population-weighted mosquito-borne viral suitability index (p-index, P). Sensitivity depicts the sociodemographic conditions that modulate the effects of hazard and exposure on a population. And LoR illustrates the health system deficits in delivering and adapting health services to populations exposed to *Aedes*-borne diseases. Sensitivity and the LoR were assessed using national and subnational indicators of socioeconomic conditions and health system conditions. A qualitative analysis with a Committee of Experts was conducted to assess the clarity, relevance, and representativeness of the theoretical definitions, as well as the operationalization of the different components of the AVI. We also asked their opinions about the credibility of AVI’s sources, its weighting and aggregation schemes, and its potential for decision-making. Then, we implemented a quantitative analysis using Ranking Agreement and Low-Vulnerability Consistency metrics, as well as a robustness and sensitivity analysis to compare the performance of different weighting schemes of the AVI components, selecting the equal weighting as the most informative and reproducible scheme. Results showed that Haiti, Nicaragua, Honduras, El Salvador, and Guatemala had the highest overall vulnerability in LAC, whereas Chile, Uruguay, Argentina, Costa Rica, and Saint Lucia had the lowest. Within Colombia, the Orinoquia, Amazon, Pacific and Caribbean regions showed the highest vulnerability in the Vichada, Vaupes, La Guajira, Choco and Amazonas departments; while Andean regions tend to have the lowest vulnerability in Quindio and Risaralda departments. Higher AVI values were observed in regions with greater socioeconomic and sanitary deficits, even among regions with geographic proximity and similar climate patterns. Discrepancies among estimated vulnerability and observed disease burden could be due to factors such factual vector abundances, population immunity, serotype changes not considered in the AVI, as well as data limitations and imputation procedures. Finally, the qualitative analysis revealed a generally positive consensus regarding the conceptualization and methodology of the AVI and supported the advocacy for more frequent and detailed data regarding social determinants of vector-borne diseases, including entomological and immunological data.

## Introduction

Vulnerability and risk assessments depend on evolving concepts derived from diverse disciplinary and methodological origins. For example, when the Intergovernmental Panel on Climate Change (IPCC) transitioned from the vulnerability-centered framework of its AR4 report (1) to the risk-centered approach introduced in the SREX and AR5 reports (2) (see Supplementary Figure 1). Similarly, the INFORM Climate Change Risk Index (INFORM-CCRI) (3) adopted a risk-centered approach, though with a distinct structural organization. These reconceptualizations have generated ongoing debate about whether vulnerability should be treated as an independent variable, embedded within risk-based models, or addressed through integrated approaches (4,5).

While the IPCC AR5/AR6 frameworks disaggregate Risk into three separate pillars (Hazard, Exposure, and Vulnerability), further fragmenting vulnerability into distinct sub-components can introduce conceptual confusion and practical hurdles during variable selection and operationalization. The present study attempts to align with the Sendai Framework Terminology on Disaster Risk Reduction (6) definitions, while prioritizing an integrated structural perspective, in which vulnerability results from physical exposure being directly coupled with hazard dynamics, while deficits in sensitivity and coping capacity (or resilience) act as modulators. In other words, we envision vulnerability as a baseline condition that precedes and enables impacts evaluation for Risk assessment, rather than a standalone component ambiguous to measure, especially in areas such as disease ecology.

In climate-sensitive infectious diseases (CSID), vulnerability and risk frameworks function as multidimensional models that link different fields like climate science, disease ecology, and social fields such as sociology and demography. However, the low diversity of theoretical models that integrates climate and social features for assessing CSID transmission limits our ability to understand and predict disease burdens across space and time (7,8). Most studies focus on characterizing hazards, such as the spatial distribution of vectors, hosts, or pathogens, and tend to neglect social factors leading to inaccurate risk estimates, misguided spatial planning and resource misallocation (8). Additionally, while assessments should integrate multiple components, this integration should preserve a clear understanding of the mechanisms and factors that influence each component individually (8).

As one of the most common CSID, dengue virus (DENV) generates about 100 to 400 million infected cases per year globally and is projected to increase in disease burden and geographic distribution (9). It has now become the fastest-growing *Aedes*-borne disease globally (10), with an estimated 40% of the world’s population at risk (11); and, in the Americas, is the most common arboviral disease, with epidemic cycles every three to five years (12). Transmission dynamics that can be influenced by several factors, including poverty (13), climatic conditions, increased human mobility, and urbanization (14). These factors can increase risk (15) and alter mosquito distribution (16), which can lead to hospital overcrowding (17).

In Latin America and the Caribbean, few studies assessed national vulnerability to *Aedes*-borne diseases (ABDs). One of them is the Mosquito Risk Index (MoRI) (18), that defines vulnerability as the proportion of the urban population without basic drinking water management, and resilience as a healthcare access and quality metric. This approach overlooks significant sociodemographic and health-related factors, including poverty and climate conditions, that have been demonstrated to play a role in dengue transmission. Other approaches, such as an Inter-American Development Bank (IBD) assessment (19) consider vulnerability as an interaction between socioeconomic and climatic factors and adaptive capacity, ignoring the concept of hazard. In Colombia, vulnerability assessments, such as the multidimensional vulnerability index (IVM) (20) and the Arbovirus vulnerability assessment (21), by the Ministry of Health (MinSalud), integrate climatic, social, and governance factors, as well as determinants of health, such as overcrowding, access to potable water, sanitation, population density, average number of health centers and household infestation indexes. Nevertheless, although these assessments adopt a multidisciplinary perspective, their health component focuses exclusively on health insurance coverage, overlooking other relevant health-related factors.

The present study aims to develop an ABDs multidisciplinary vulnerability framework (AVF), that addresses the knowledge gaps identified in previous vulnerability assessments for *Aedes*-borne diseases; using dengue as a case study. Here, we introduce the *Aedes-*borne diseases Vulnerability Indicator (AVI), a composited indicator designed to characterize vulnerability to dengue transmission by integrating three complementary components: (a) population-weighted mosquito viral suitability (p-Index P), which jointly captures exposure and hazard; (b) sociodemographic sensitivity; and (c) lack of resilience of health system (LoR). We applied the AVI in 22 LAC countries and 31 departments of Colombia. The AVI can be applied even in settings where official epidemiological or entomological data are limited or unavailable.

## Materials and Methods

### The *Aedes*-borne diseases Vulnerability Framework (AVF)

Our *Aedes*-borne diseases Vulnerability Framework (AVF) conceptualizes vulnerability as the susceptibility to *Aedes*-borne arboviruses driven by the interplay of environmental, social, and health factors alongside unknown population immunity, spanning four core components (as illustrated in Figure 1): Hazard, Exposure, Sensitivity, and Lack of Resilience (LoR). Building on this conceptualization, we envision that risk assessments could be performed as an extension of this framework, with risk determined by a community’s vulnerability and the magnitude of the resulting impacts over a defined period. Such impacts could be quantified using measures such as DALYs, costs of illness, or avoidable mortality. Although outbreak impacts are not explicitly incorporated into the AVI, these measures can provide an independent basis for evaluating its ability to stratify observed dengue burden.

**Fig 1.**
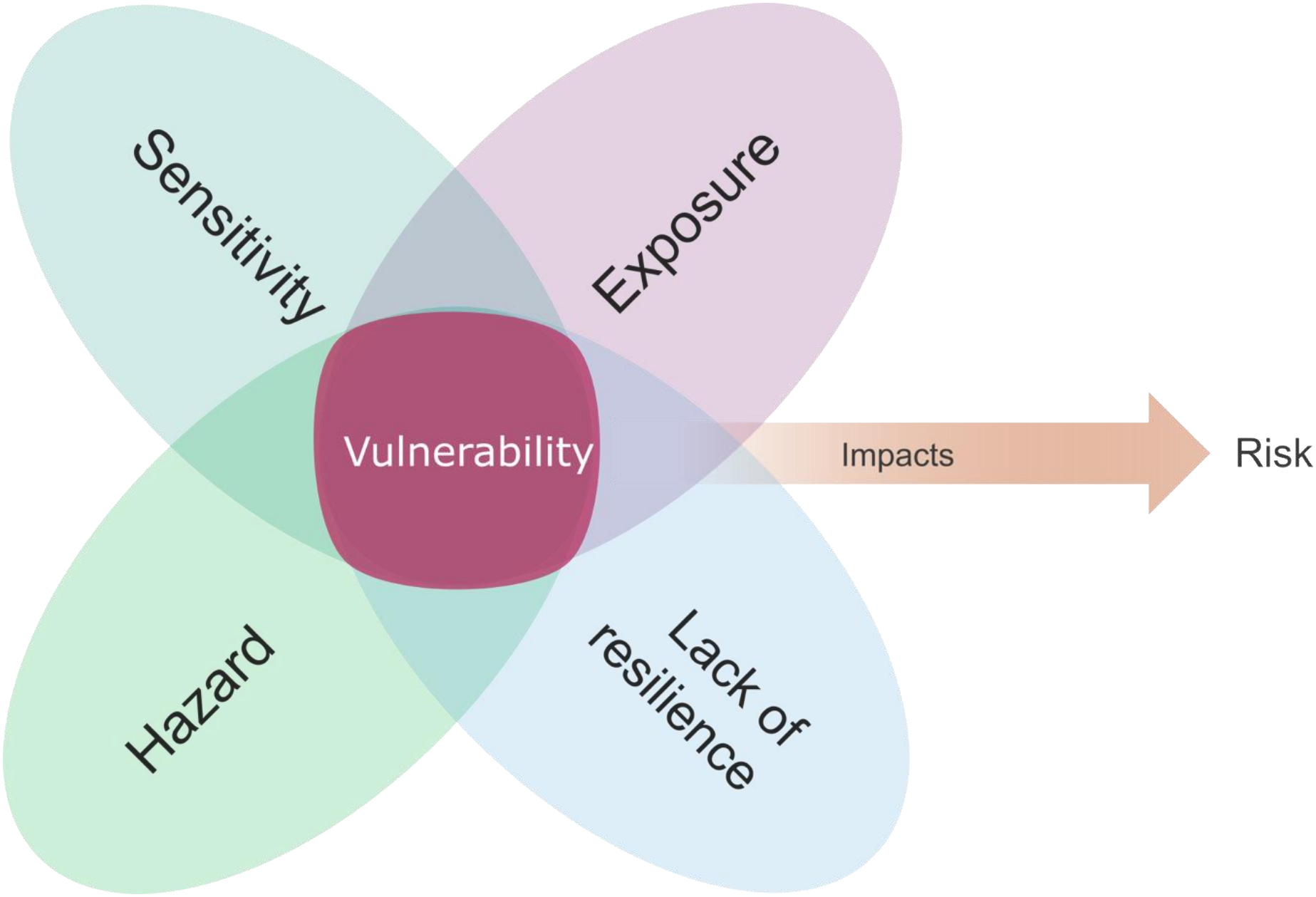
The Aedes-borne diseases Vulnerability Framework (AVF). Vulnerability reflects the interaction of hazard, exposure, sensitivity and health system lack of resilience (LoR), which together determine the susceptibility of a region to *Aedes*-borne due to the interaction of environmental, social, and health conditions in a population with unknown immune status. Hazard represents the viral potential of *Aedes* mosquitoes in a region to generate an outbreak of cases or an increase in the burden of a disease transmitted by this vector, facilitated by climate conditions. Exposure is the favorability for the transmission or arboviruses, given the population density and vectorial capacity of *Aedes* mosquitoes in a region. Sensitivity is the sociodemographic conditions related to housing conditions, overcrowding, and access to public services that modulate the effect of the hazard and/or exposure in a population. And, the Health System Lack of Resilience is the estimated deficit of the health system to provide, maintain, and adapt the delivery of health services to a population exposed to diseases transmitted by *Aedes* mosquitoes. Finally, Risk reflects the potential for these vulnerabilities to result in measurable Impacts on a community, such as realized health, economic, social, and/or environmental consequences.

### Description of the *Aedes*-borne diseases Vulnerability Indicator (AVI)

The *Aedes*-borne diseases Vulnerability Indicator (AVI) follows the composite indicator methodology developed by the Organization for Economic Co-operation and Development (OECD) and the Joint Research Centre-European Commission (JRC) (22). The indicator comprises three components (Equation 1): (a) population-weighted mosquito viral suitability (p-Index P), which jointly capture Hazard and Exposure dimensions (b) sociodemographic Sensitivity and (c) LoR. Equation 1 formalizes the mathematical aggregation of the four dimensions into three components, as well as their respective weights.

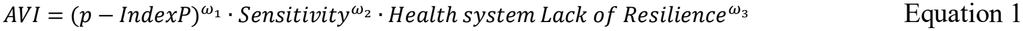

To evaluate the performance of the AVI and explore its receptivity among the scientific community and decisionmakers, the indicator was calculated at two complementary spatial scales: national across Latin America and the Caribbean (LAC), and departmental across Colombia, using an AVI resulting scale between 0 and 1. Subsequently, an Expert Committee was formed, focusing on engaging researchers, public health officials, and institutional leaders with specialized expertise at the intersection of climate change, infectious disease dynamics, mathematical modeling, disaster risk management, and global health policy across Latin America and internationally. The committee included key representatives from academic institutions, national health ministries and risk management agencies, multilateral public health organizations, and regional research initiatives. Seventeen of the thirty-nine invited leads participated in the committee (see Supplementary Material for the committee composition and experts’ affiliations).

Each committee member completed a survey independently after watching an explanatory video describing the indicator, its methodology, and main results. They assessed the clarity, relevance, and representativeness of the AVI theoretical definitions (AVF), as well as the definitions of the different components of the AVI (using consistency instead of representativeness). We also asked their opinions about the credibility of AVI’s sources, its weighting and aggregation schemes, and its potential for decision-making. Comments were inductively and thematically analyzed (23) to identify recurring strengths, limitations, and recommendations.

This consultative process directly informed the refined definitions, variable selections, and rationale presented in Table 1 (the adjustments are further explained in the qualitative assessment results and in the Supplementary Table 2). Methodological details regarding variable selection, estimation, aggregation, and robustness analyses are provided in the following subsections, as well as the performance of four different weighting schemes of the indicator components.

**Table 1.** Component and subcomponents of vulnerability indicator. Rationale of the vulnerability, exposure, hazard, sensitivity, and health system lack of resilience definitions and mechanisms.

| **Concept** | **Definition** | **Variable or mechanism** | **Rationale in the AVI** |  |
|  |  |  | **National level (LAC region)** | **Subnational level (Colombia)** |
|---|---|---|---|---|
| Vulnerability | It is the susceptibility of a region to *Aedes*-borne diseases due to the interaction of environmental, social, and health conditions in a population with unknown immune status. | Potential for dengue burden | Conceptualized as a function of Hazard, Exposure, Sensitivity, and Health system Lack of Resilience |  |
| Hazard | The viral potential of *Aedes* mosquitoes in a region to generate an outbreak of cases or an increase in the burden of a disease transmitted by this vector, facilitated by climate conditions. | The transmission potential of a female mosquito | Assessed as a population-weighted mosquito viral suitability (p-Index P) |  |
| Exposure | It is the favorability for the transmission or arboviruses, given the population density and vectorial capacity of *Aedes* mosquitoes in a region. | The vector to human population ratio |  |  |
| Sensitivity | The sociodemographic conditions related to housing conditions, overcrowding, and access to public services that modulate the effect of the hazard and/or exposure in a population. | Main components of the sociodemographic factors, mainly at household level | Assessed as the Multidimensional Poverty headcount ratio (World bank) (% of population) (MPHR) | Assessed as the Housing Deficit index |
| Health system Lack of Resilience | It is the estimated deficit of health system to provide, maintain, and adapt the delivery of health services to a population exposed to diseases transmitted by *Aedes* mosquitoes. | Deficits on the main components of the health system | Assessed as the deficit on the Universal Health Coverage service on infectious disease sub-index. | Assessed as a measure of the interaction of the indicator of avoidable mortality through health services and Indexes of Potential and Real Access to Health Services. |

### Population-weighted Mosquito Viral Suitability (p-Index P) measures hazard and exposure

The mosquito viral suitability Index P (24), is a mathematical expression (detailed in the Supplementary Material) derived from the basic reproductive number (R0) of mosquito-borne viruses. It quantifies the transmission potential associated with an adult female mosquito under a given set of environmental conditions and, while it does not directly define an epidemic threshold, it provides information on temporal variation in transmission suitability and its potential magnitude.

We derived a population-weighted Index P (p-Index P) from 2000 to 2024 using the *MVSE* R package (25) by integrating climate reanalysis with gridded population data (data sources and merging are described in the Supplementary Material). To estimate the p-Index P at the national and subnational levels, grid cells with values above zero were weighted by population proportion relative to their administrative unit and aggregated within its boundaries. By accounting for human population distribution, this approach yields spatially aggregated mosquito viral suitability (Hazard) estimates based on the assumption that areas with higher population density experience greater contact between people and vectors (Exposure).

### Description of the sensitivity component

The variables considered for this component were informed by a review of factors related to dengue disease transmission in the literature consulted by the authors. This literature highlighted sociodemographic factors such as access to public services, poverty, education and income inequality (20,26–28), population dynamics (28), and access to healthcare (27,29–31). At the national level across LAC region, we operationalized sensitivity using the Multidimensional Poverty headcount ratio (World bank) (% of population) (MPHR) as a composite proxy of the percentage of the population living in multidimensional poverty, or socioeconomic deprivation, according to the World Bank’s Multidimensional Poverty Measure (MPM). MPHR data were obtained from the World Bank for the 2000 – 2024 period (32,33). Missing observations within the series were estimated using spline-based linear interpolation, while missing observations at the beginning or end of the series were addressed with last observation carried forward (LOCF) and next observation carried backward (NOCB), respectively (more details in Supplementary material).

At the subnational level in Colombia, we used the Housing Deficit indicator for the 2010 – 2023 period, based on data availability. This indicator, derived from the National Quality of Life Survey by the National Administrative Department of Statistics (DANE) (34), was used as a proxy for sociodemographic conditions in Colombian departments. Housing Deficit values were obtained directly from DANE for 2018–2023. For 2010– 2016, departmental estimates were derived from earlier survey data, according to their corresponding municipalities (see Supplementary Material). For 2017, only national data was available; therefore, this year’s values were estimated for each department using linear interpolation based on splines.

Both, the MPHR used at the LAC region and the Housing Deficit indicator used for Colombian departments were normalized with the theorical limits using 0 as the minimum value and 100 as the maximum. Missing observations within the series were estimated using spline-based linear interpolation.

### Description of the health system lack of resilience component (LoR)

At the national level across LAC, LoR was implemented using the WHO Universal Health Coverage (UHC) on infectious disease sub-index (35) as a proxy for ABDs, taking into account the absence of a health indicator with similar characteristics specific to these diseases. Because higher UHC values indicate greater system coverage, we calculated its mathematical complement (100 – UHC infectious disease) to represent the health system lack of resilience. Both the MPHR and the UHC on infectious diseases subindex include drinking water and sanitation as social determinants of health. However, they are used to measure conceptually different dimensions and are therefore considered complementary and not redundant. In the MPHR, a lack of safe drinking water and sanitation manifests as household material deprivation alongside monetary poverty, education and other infrastructure conditions. This information is summarized in a single value representing the percentage of the population experiencing such deprivations. In contrast, in the UHC on infectious diseases, safe drinking water and sanitation are measured using the WASH index and are part of a set of indicators representing the coverage of essential infectious disease control interventions. Thus, higher LoR values indicate lower delivery and adaptation of the health service and, consequently, more limited capacity to respond to infectious disease threats.

In Colombian departments, LoR was estimated by calculating a unique Euclidean distance between three health system indicators to reflect their interaction: mortality avoidable through health services (MESS) from 2010 to 2021, the potential healthcare access index (p-IASS) from 2018 to 2022, and the real healthcare access index (r-IASS) over the same period. The r-IASS captures effective access to health care services, whereas the p-IASS reflects the availability of healthcare resources and infrastructure (36). The process of calculating this Euclidean distance is available in the Supplementary Material. To generate a complete time series, missing intermediate observations were estimated using spline-based linear interpolation, while missing data at the beginning or end were filled using the Last Observation Carried Forward (LOCF) and the Next Observation Carried Backward (NOCB), respectively (more details in Supplementary material). The imputation percentage for p-IASS and r-IASS was 64.29%, and for MESS, it was 14.29%.

### Aggregation and weighting of the *Aedes*-borne Vulnerability Indicator components

We used multiplicative aggregation, which limits compensation across components and ensures that low values in any single component constrain the overall indicator. To select a weighting scheme, we compared three alternative strategies: 1) an AVI quantile-based weighting scheme (AVI-Q); 2) an equal-weight AVI (AVI-E), in which the three components were assigned equal weights; and 3) a PCA-based AVI (AVI-PCA), in which component weights were derived from the loadings of the first principal component. All three approaches differing only in how the contribution of each component was determined.

### Weighting by quantile regression

ABD incidence is influenced by multiple biological and social factors not explicitly captured by AVI. These unmeasured factors may contribute to substantial heterogeneity in the relationships between AVI components and observed incidence, including heteroscedasticity that may not be adequately characterized by standard mean regression. Quantile regression addresses this limitation by modelling different conditional quantiles of the outcome directly. In particular, upper quantile regression allows the associations between AVI components and incidence to be estimated under conditions associated with relatively high observed transmission, while reducing the influence of settings in which favorable environmental and socioeconomic conditions coincide with low reported incidence (37). The complete rationale of the quantile method is available in the Supplementary Material.

The direction assigned to each component was defined as positive based on its conceptual relationship with underlying ABD vulnerability, rather than directly from the signs of the estimated coefficients. This distinction is particularly important for LoR, which was specified as a priori as positive relationship with vulnerability, consistent with the conceptual framework that lower health-system resilience increases underlying vulnerability. However, its estimated association with reported dengue incidence may differ in direction because stronger health systems may detect and report a greater proportion of dengue cases.

### Weighting by principal components analysis, equal weighting, and weighting with emphasis on Hazard and Exposure

Weights were derived using principal component analysis (PCA) for the AVI-PCA weighting scheme. The contribution of each component was calculated as the square loading of each variable on the selected principal component. These contributions were then normalized by the total sum; therefore, the final weights sum to 1. Equal weights were assigned to all components of the index in the AVI-E weighting scheme. And, after consultation with the Expert Committee, an additional weighting scheme (AVI-C) that emphasizes the importance of p-Index P was considered, as it captures both Hazard and Exposure dimensions of vulnerability. Further details on the expert consultation and the rationale for this alternative scheme are provided in the qualitative assessment results.

### Quantitative assessment of the indicator

The AVI schemes were evaluated against observed dengue burden, quantified by DALYs rate standardized by age to assess the concordance between the two indicators. We used IHME dengue burden data for the LAC region. For Colombia we calculated the departmental disease burden for dengue due to the absence of disease burden data at the spatial and temporal resolution used in this study (Additional information in supplementary material). DALYs rates serve as an assessment metric for AVI, given their capacity to encompass both the fatal and non-fatal dimensions of a disease, in addition to the healthy lifespan lost by the population due to the disease. By contrast, metrics such as incidence or mortality may lead to an underestimation of the true disease burden at the population level. However, the burden of disease depends largely on adequate notification of cases, which in turn depends on the reporting capacity of the health system.

For the quantitative assessment we used two complementary criteria: rank agreement (RA) and low-vulnerability consistency (LVC). These criteria assess, respectively, whether the AVI reproduces the relative ordering of observed dengue burden across settings and whether settings classified as having low vulnerability are consistently associated with low observed burden. RA was assessed using Spearman’s rank correlation coefficient between each AVI and its corresponding dengue DALYs rate ranking. Correlations were calculated annually to assess the consistency of the cross-country ranking generated by each AVI over time. For the LVC criterion, low-vulnerability settings were defined, for each year, as countries falling within the lowest quartile of the corresponding AVI distribution, whereas high dengue burden was defined as countries falling within the upper quartile of the DALYs rate distribution. The LVC score was then calculated according to Equation 2 as:

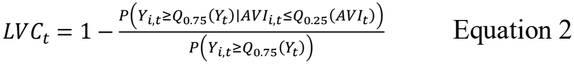

Thus, LVC = 1 indicates that no low-vulnerability settings experienced dengue burden in the upper quartile, whereas LVC = 0 indicates no reduction relative to the overall probability of observing high dengue burden. Values below zero indicate progressively greater inconsistency between low AVI values and high observed burden. High AVI values are not expected to necessarily translate into high burden, as vulnerability represents the potential for adverse outcomes rather than their inevitable occurrence. In contrast, high observed DALYs rate among settings classified as low vulnerability represent a stronger inconsistency with the intended conceptual interpretation of the AVI.

Finally, to evaluate the structural stability and empirical validity of the AVI, a sensitivity and robustness analysis was conducted (22). First, we assessed weighting scheme sensitivity by calculating country vulnerability scores and annual relative rankings across the four distinct weighting scheme (AVI-C, AVI-Q, AVI-E, and AVI-PCA). Second, to evaluate the conceptual necessity and contribution of each structural dimension, a component ablation study was implemented across all seven possible monovariate, bivariate, and trivariate component combinations, for each weighting scheme. Finally, the external validity of each weighting scheme and ablated model was evaluated against DALYs rate using Fisher Z-transformed Spearman correlations and the LVC score. To determine whether differences in external validity between ablated models and the full index were statistically significant we implemented a non-parametric paired.

### Ethical considerations

This study is classified as “research without risk” under Article 11 of Resolution 8430 of 1993 of the Colombian Ministry of Health. The aggregation of data was based on anonymized open data sets, which were then utilized for the construction of AVI indicator and subsequent quantitative assessments. The qualitative assessment entailed a consultation with experts. The consultation was conducted voluntarily by the experts after being informed of its purpose, duration, and how the information would be processed, and after giving their consent. The experts voluntarily provided information about their name and institutional affiliation. Moreover, this consultation did not involve any intervention or intentional modification of the participants’ biological, physiological, psychological, social variables. Additionally, it did not address sensitive behavioral aspects, using aggregated responses that did not allow for individual identification. The attribution of the experts’ names, areas of expertise, and institutional affiliation in the acknowledgments and supplementary materials was executed after the procurement of explicit authorization from each expert. The names of experts who did not wish to be mentioned or who did not provide written authorization were removed.

## Results

### Components of the *Aedes*-borne Vulnerability Framework

Figure 2 shows the spatial distribution of the mean historical viral suitability (2000–2024), the cumulative contribution of individual pixels to the Index P, and suitability anomalies during the most recent La Niña (2020–2022) and El Niño (2023–2024) events across LAC region, with a more detailed representation of Colombia at the departmental level. Historically, areas of high-viral-suitability areas were concentrated in low-latitude, low-elevation tropical regions, whereas high-elevation areas of the Andes consistently exhibit lower suitability. Suitability anomalies were predominantly negative across tropical South America during La Niña (2020–2022), although spatial heterogeneity was evident. In contrast, El Niño (2023–2024) was associated with a more spatially heterogeneous pattern, characterized by positive anomalies across parts of Central America, Mexico, and northern and eastern South America, alongside negative anomalies in portions of the Amazon Basin and the Andean region.

**Fig 2.**
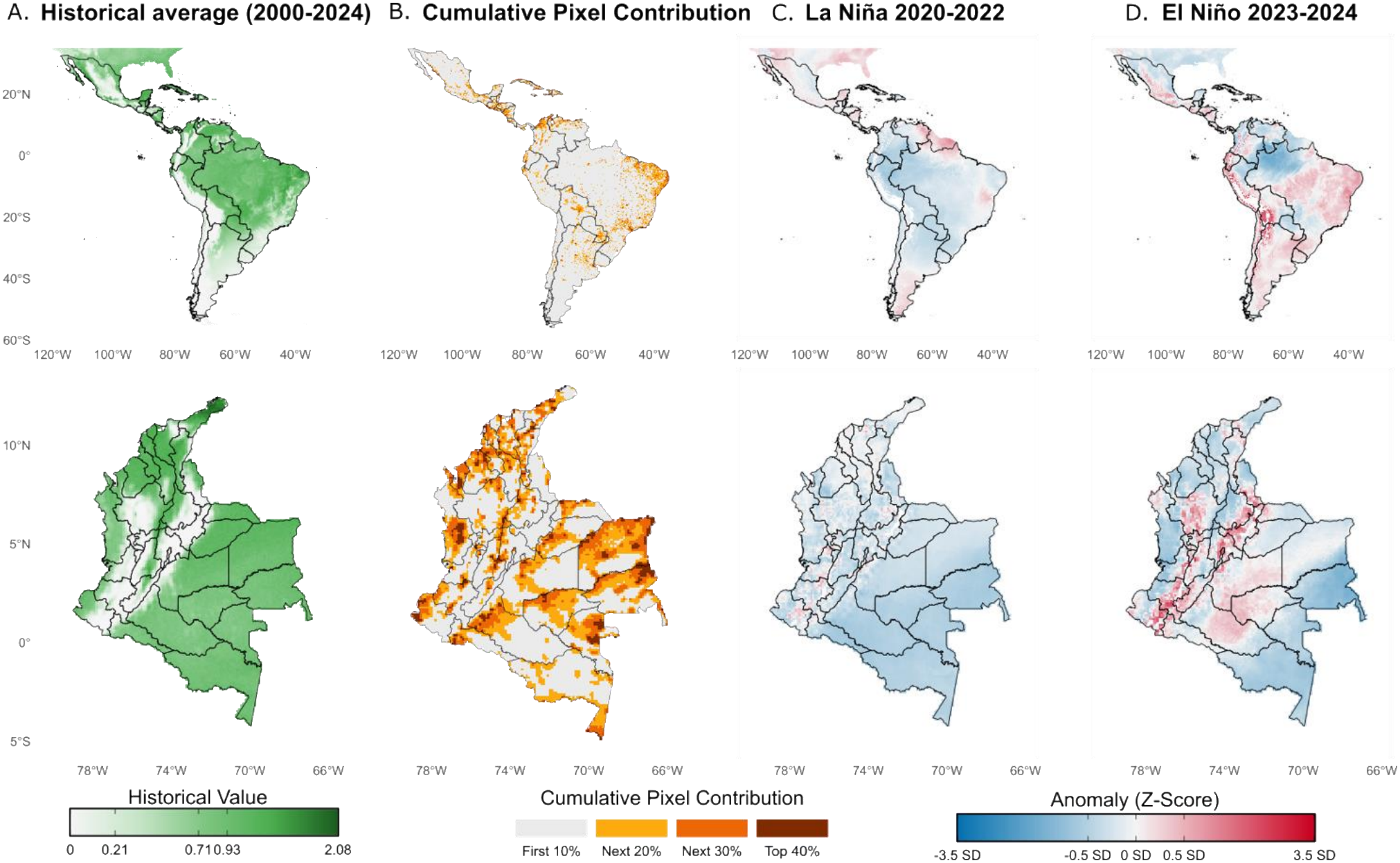
Mosquito viral suitability (P-index) across Latin America and the Caribbean (LAC), modeled for dengue virus transmission by Aedes aegypti. (A) Historical mean suitability (2000–2024), highlighting higher values in tropical lowlands and lower suitability at high elevations along the Andes. (B) Cumulative pixel contribution to the P-index, illustrating the spatial concentration of higher-contributing pixels. (C) Standardized suitability anomalies (Z-scores) during La Niña (2020–2022), characterized by predominantly negative anomalies across tropical South America. (D) Standardized suitability anomalies during El Niño (2023–2024), showing a heterogeneous spatial pattern with positive anomalies across parts of Central America, Mexico, and northern and eastern South America, alongside negative anomalies in portions of the Amazon Basin and Andean region.

The p-Index P identifies areas where climatic suitability for viral transmission coincides with population distribution, highlighting densely populated areas where the potential for human exposure may be greater. Figure 2 A, B compares the distribution of historical values of Index values with the cumulative population-weighted contribution of individual pixels across LAC countries and Colombian departments. These visualizations illustrate how relatively geographic areas can account disproportionate share of aggregated viral suitability within the AVI, integrating climatic and demographic information from finer spatial resolutions into national and subnational estimates.

Regarding the sensitivity and lack of resilience components, data were available for 22 of the 33 countries in the LAC region: Argentina, Belize, Bolivia, Brazil, Chile, Colombia, Costa Rica, Dominican Republic, Ecuador, El Salvador, Guatemala, Haiti, Honduras, Jamaica, México, Nicaragua, Panama, Paraguay, Peru, Saint Lucia, Suriname and Uruguay (Figure 3). The underlying indicators used to estimate sensitivity and LoR, the MPHR and UHC on infectious disease subindex, respectively, are described in the Supplementary Materials. Both components exhibit relatively limited temporal variation within countries but substantial variation across countries. At the departmental level in Colombia, sensitivity exhibited greater temporal variability than LoR. Nevertheless, this can be explained by the amount of imputation required to construct the LoR component (Figure 3). Temporal patterns differed across departments, with changes in sensitivity and LoR not necessarily occurring simultaneously.

**Fig 3.**
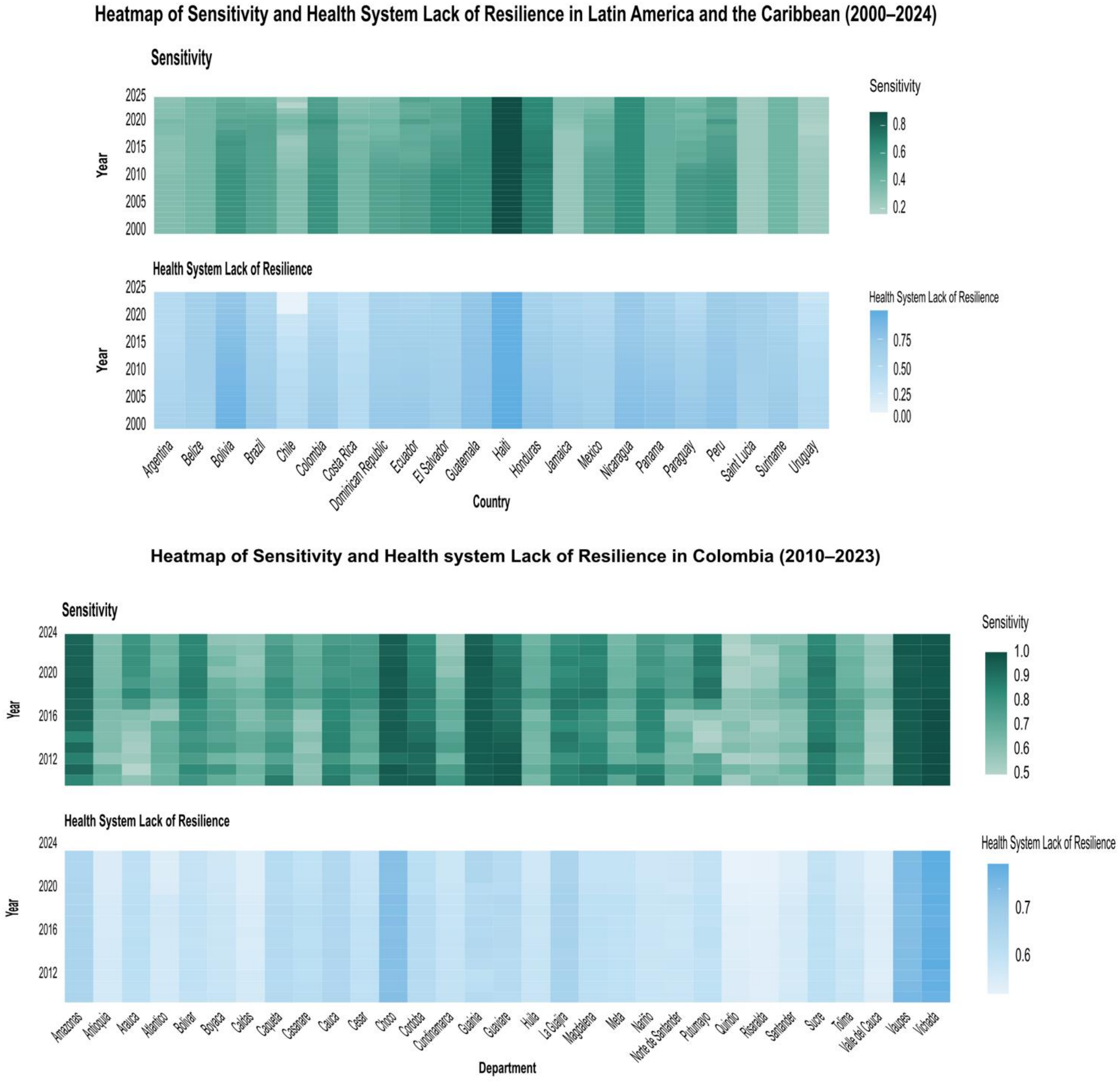
Temporal evolution of the sensitivity and health system lack of resilience in the LAC region and in Colombia during the study period. The graph shows the temporal dynamics of sensitivity and health system lack of resilience in various countries in Latin America and the Caribbean from 2000 to 2024, and subnational units (departments) in Colombia from 2010 to 2023, showing the annual patterns of change and the areas with persistent trends over the years.

### Quantitative assessment of weighting schemes of the *Aedes*-borne diseases Vulnerability Indicator components

The quantile threshold was defined as the mean percentile at which dengue incidence exceeded the standard deviation-based outbreak definitions (38), yielding a threshold of the 0.898 percentile for Latin America and the Caribbean (LAC) and 0.676 for Colombia. Table 2 presents the weights estimated using the *qgam* R package (39) for the quantile-based weighting scheme (AVI-Q), the principal component based weighting scheme (AVI-PCA), the equal weighting scheme (AVI-E), and weighting scheme with emphasis on Hazard and Exposure (AVI-C); together with the rank agreement (RA) and low-vulnerability consistency (LVC) assessments at the national (LAC) and subnational (Colombia) levels, using the corresponding dengue DALYs standardized by age rate.

**Table 2.** Estimated components weights and quantitative assessments for the three weighting schemes: quantile-based AVI (AVI-Q), equal-weight AVI (AVI-E), and PCA-based AVI (AVI-PCA). For AVI-PCA, the first principal component (PC1) explained 62.36% and 73.21% of the total variance in LAC and Colombia, respectively, and was therefore retained to derive the component weights. Signs of the resulting AVI-Q weights were stablished as positive a priori even when the health system LoR resulted in a negative value (for the LAC data) reflecting that health systems with higher deficit tend to have weaker survey. To prevent circularity and account for reporting noise, AVI-Q weights were calibrated on 70% of randomly sampled years across 100 Monte Carlo splits and validated strictly on the unseen 30%. Mean rank agreement and annual ranges were obtained by averaging annual Spearman correlations on Fisher’s Z scale, with 95% confidence intervals estimated via a spatial-unit cluster bootstrap (B=2000).

| **Model** | **AVI components weights** |  |  | **Quantitative assessment** |  |  |
|  | **Exposure and Hazard (p-Index P)** | **Sensitivity** | **Health system Lack of Resilience** | **Mean Rank Agreement [95% CI]** | **Rank Agreement Range (Annual) [min, max]** | **Low-Vulnerability Consistency** |
|---|---|---|---|---|---|---|
| *National (LAC)* |  |  |  |  |  |  |
| AVI-Q | 0.153 [0.102 – 0.247] | 0.086 [0.070 – 0.110] | 0.761 [0.649 – 0.824] | ρ = 0.448 [-0.029 – 0.799] | [0.136, 0.653] | 0.774 |
| AVI-E | 0.333 | 0.333 | 0.333 | ρ = 0.540 [0.066 – 0.858] | [0.291, 0.669] | 0.867 |
| AVI-PCA | 0.044 | 0.471 | 0.485 | ρ = 0.489 [0.059 – 0.807] | [0.303, 0.610] | 0.967 |
| AVI-C | 0.5 | 0.25 | 0.25 | ρ = 0.496 [0.036 – 0.820] | [0.177, 0.658] | 0.767 |
| *Subnational (Colombia)* |  |  |  |  |  |  |
| AVI-Q | 0.349 [0.241 – 0.523] | 0.081 [0.003 – 0.243] | 0.57 [0.258 – 0.737] | ρ = 0.382 [0.048 – 0.642] | [-0.041, 0.746] | 0.670 |
| AVI-E | 0.333 | 0.333 | 0.333 | ρ = 0.261 [0.060 – 0.434] | [-0.263, 0.668] | 0.653 |
| AVI-PCA | 0.252 | 0.394 | 0.354 | ρ = 0.235 [0.026 – 0.419] | [-0.310, 0.630] | 0.581 |
| AVI-C | 0.5 | 0.25 | 0.25 | ρ = 0.268 [0.071 – 0.442] | [-0.284, 0.667] | 0.653 |

The mean Sperman correlation coefficient estimated, using Fisher’s z-transformation and confidence intervals estimated via a spatial-unit cluster bootstrap (B=2000), indicated a positive alignment between country rankings of AVI and disease burden over time for all weighting schemes except AVI-Q. Colombian departments, on the other hand, display a positive correlation coefficient between AVI and DALYs rate for all weighting schemes but with a weaker magnitude. Year-by-year validation reveals positive rank agreement (ρ>0) across LAC region (2000–2023), whereas subnational estimates across Colombian departments (2010–2023) exhibit greater inter-annual variability (Supplementary Figure 4). Across both spatial scales, equal-weighted AVI-E matches or outperforms data-driven AVI-PCA and expert-weighted AVI-C, while AVI-Q yields its greatest gains at the finer departmental scale in Colombia.

Regarding the Low-Vulnerability Consistency (LVC), higher values were found in the AVI applied at LAC region scale compared to the assessments at subnational scale in Colombia. At national level, the AVI-Q weighting scheme misclassified Costa Rica (2003, 2005, 2005, 2010, 2013, and 2016) and Paraguay (2020); the AVI-E misclassified Costa Rica (2005, and 2010), Paraguay (2020), and Saint Lucia (2020); the AVI-PCA misclassified Saint Lucia (2020); and the AVI-C misclassified Costa Rica (2003, 2005, 2006, 2010, 2013, and 2016) and Paraguay (2020). At subnational level, the four weighting schemes misclassified Risaralda (2010, and 2017), Caldas (2011, and 2017), Quindío (2011, and 2014), Boyacá (2016), Valle del Cauca (2016, and 2020), and Cauca (2020).

Across both spatial scales, national and subnational, the robustness and sensitivity analysis suggested that the AVI-E weighting scheme serves as a robust and balanced baseline, as seen in Table 3. At national scale (LAC region), AVI-E has strong alignment with statistical (AVI-PCA) and experts-driven (AVI-C) weighting schemes, displaying low rank displacement (mean rank shift between 1.568 and 1.89 positions) and high top-quartile overlap (between 64.2 and 70.5 percent). At subnational scale (Colombian departments), AVI-E has minimal ranking shifts in comparison to AVI-PCA and AVI-C (less than one position), low quartile shift rates (≤8.0%), and low- and top-quartile overlaps between 82.1% and 98.2%. However, the AVI-Q induced a moderate structural reordering yielding a mean rank shift of 3.15 positions and a quartile shift rate of 32.8%, while maintaining an 83.6% and 63.50% overlap in identifying low and top-priority departments, respectively.

**Table 3.** Rank sensitivity and quartile stability relative to Equal Weighting (AVI-E). Summary metrics evaluating rank shifts (mean, median, and maximum) and quartile consistency (quartile shift rate, top-quartile overlap, and low-quartile overlap) across alternative weighting schemes (AVI-Q, AVI-PCA, and AVI-C) benchmarked against the neutral equal-weighted baseline (AVI-E) at both regional (LAC) and subnational (Colombia) scales

| **Model** | **Mean Rank Shift** | **Median Rank Shift** | **Max Rank Shift** | **Quartile Shift Rate (%)** | **Top-Quartile Overlap (%)** | **Low-Quartile Overlap (%)** |
|---|---|---|---|---|---|---|
| *National (LAC* |  |  |  |  |  |  |
| AVI-Q | 1.681 | 1 | 8 | 31.19 | 64.20 | 73.3 |
| AVI-PCA | 1.890 | 2 | 7 | 26.9 | 67.7 | 84.4 |
| AVI-C | 1.568 | 1 | 8 | 31.1 | 70.5 | 72.2 |
| *Subnational (Colombia)* |  |  |  |  |  |  |
| AVI-Q | 3.15 | 2 | 13 | 32.8 | 63.5 | 83.6 |
| AVI-PCA | 0.812 | 1 | 5 | 12.1 | 88.2 | 86.7 |
| AVI-C | 0.888 | 1 | 5 | 8.0 | 82.1 | 98.2 |

Finally, across both spatial scales, paired bootstrap resampling showed that while some sub-models yielded correlation gains against DALYs rate, retaining the full trivariate model could prevent over-fitting to localized drivers (when selecting a data-driven scheme weighting such as AVI-Q) and promote a more comprehensive vulnerability assessment. The component ablation heatmaps in Supplementary Figure 5 revealed a scale-dependent divergence in component necessity between regional and subnational levels. In the LAC region, omitting health system LoR maintains or slightly improves external validity (Δρ = -0.010 to -0.067), whereas removing Sensitivity caused the most severe performance decline (Δρ = +0.207 to +0.346, p<0.05). Conversely, in Colombian departments, the pattern differs: omitting Sensitivity preserves performance (Δρ = -0.024 to - 0.182), while omitting health system LoR induces significant performance losses (Δρ = +0.039 to +0.125, p<0.05). This spatial shift might be explained due to macro vulnerability across LAC is driven primarily by broad climatic and structural population gradients, whereas subnational variation within Colombia, where climate within departments is more homogeneous, vulnerability is heavily modulated by local health system infrastructure and capacity deficits.

### The *Aedes*-borne Vulnerability Indicator for LAC countries and Colombian subnational units

Given the results of the quantitative assessment of the weighting schemes, we adopted a parsimonious decision on the type of weighting to use, selecting the AVI-E scheme. This decision is supported by the competitive performance of the equal weighting, which allows the dimensions of hazard, exposure, sensitivity and LoR to be incorporated with equal relevance. This enables a multidimensional vulnerability analysis to be conducted at national and subnational levels, even in settings with limited data. The Figure 4 shows the resulting distribution of the AVI values across LAC region and Colombia, as well as the contribution of its components to the final value.

**Fig 4.**
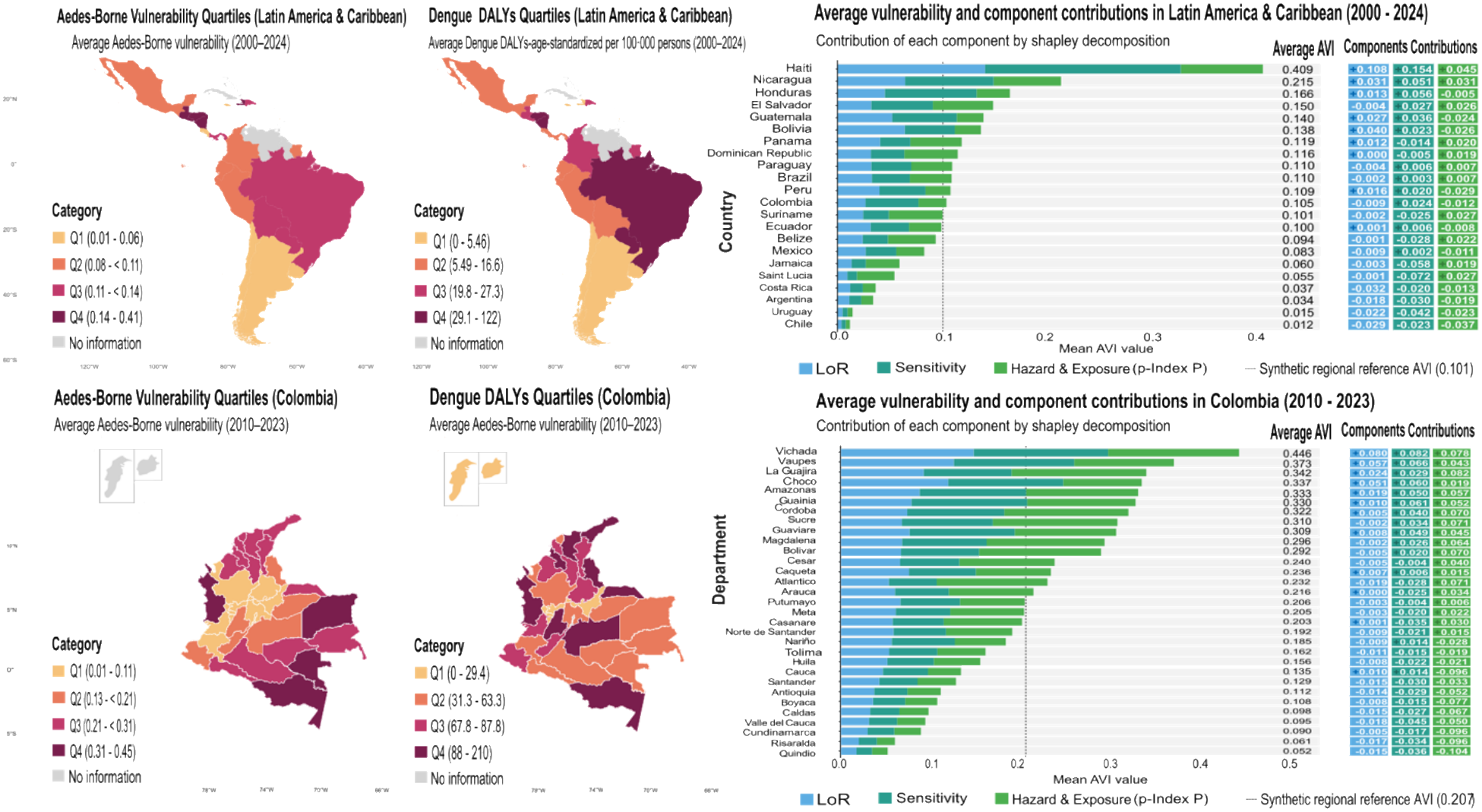
Distribution of Aedes-borne vulnerability, age-standardized dengue burden, and the contribution of components to vulnerability in the LAC region and Colombia. Choropleth maps show the distribution of AVI quartiles and age-standardized dengue burden in the Latin American and Caribbean (LAC) region and Colombia for the entire study period (2000–2024 and 2010–2023, respectively). On the right, the graphical and numerical representation show the contribution of the indicator’s components at the hazard and exposure, sensitivity and LoR levels within the synthetic regional reference values of the AVI for LAC and Colombia during each study period. The contribution of each component shows which components increase vulnerability relative to the reference value (indicated by a positive sign) and which decrease it (negative sign). Disease burden data for the LAC region are from the IHME. The subnational disease burden for Colombia was calculated by the authors.

In the Latin America and Caribbean region, the highest levels of vulnerability are found in Central America, and the lowest in the Southern Cone. Among the 22 countries analyzed in Latin America and the Caribbean, a high degree of consistency is observed, as most countries that fall into the third or fourth quartile of age-standardized dengue DALYs rate per 100,000 inhabitants also fall into third quartile (medium-high) of fourth quartile (high) of vulnerability to diseases transmitted by *Aedes* mosquitoes. However, Haiti falls in the Q4 quartile of vulnerability and in the first quartile of disease burden, while Bolivia falls in the third quartile of vulnerability and in the second quartile for disease burden. On the other hand, Costa Rica was classified as a country with low vulnerability, placing it in Q1, but it exhibited a medium-to-high disease burden in Q3. In the case of Colombia and Suriname, these countries were classified as having medium-low vulnerability, placing them in Q2, but they exhibited a disease burden in Q3. Performing an analysis year-by-year basis, it is observed discrepancies only in Costa Rica in two years, and in Paraguay and Saint Lucia in one year.

In Colombia, the highest levels of *Aedes*-borne vulnerability are found primarily in the Orinoquia and Amazon regions (Vichada, Vaupes, Amazonas and Guainia), the Pacific region in the department of Choco, and the Caribbean region (Cordoba, Sucre, and La Guajira), which are within the Q4 high vulnerability quartile. The lowest vulnerability is in the Andean region in the departments of Quindío, Risaralda, Cundinamarca, and Valle del Cauca, which fall into the Q1 low vulnerability quartile. However, the departments of Huila, Tolima, and Meta were classified as having medium-low vulnerability, falling within the Q2, but these departments fall within the highest quartile for disease burden. Finally, the Q3 medium-high vulnerability quartile is mainly distributed in the rest of the Caribbean departments, and Eastern Andes foothills. An analysis of annual consistency revealed discrepancies only in Risaralda, Caldas, Quindío, and Valle del Cauca over a two-year period, and in Boyacá and Cauca over a one-year period.

Furthermore, Figure 4 shows the contribution of each one of the components (Hazard & Exposure, Sensitivity, and LoR) to the AVI synthetic regional reference for each administrative unit. The contribution of each component shows how vulnerability in each administrative unit increases or decreases relative to the reference value. The regional synthetic reference AVI was obtained by calculating the AVI using the average values of each component during the study period. This provided a reference value for each component. Due to the calculation methodology described above, the reference synthetic AVI value differs from the regional average AVI value. For LAC the regional reference synthetic AVI and regional average AVI are 0.101 and 0.113, and for Colombia, are 0.207 and 0.219, respectively (more details in Supplementary material). In the LAC region, the countries with vulnerability values greater than the synthetic AVI reference are Haiti, Nicaragua, Honduras, El Salvador, Guatemala, Bolivia, Panama, the Dominican Republic, Paraguay, Brazil, Peru, and Colombia. Haiti is the country with the highest vulnerability (0.409). The sensitivity component (+0.154) most increases its vulnerability compared to the AVI synthetic regional reference, followed by LoR (+0.108), and, to a lesser degree, hazard and exposure (+0.045). Chile is the country with the lowest vulnerability (0.012), primarily driven by hazard and exposure, which most decrease its vulnerability relative to the AVI synthetic reference value (−0.037). The next most significant factors that decrease its vulnerability are LoR (−0.029) and sensitivity (−0.023). When comparing countries with similar vulnerability values, it is observed that the contributions of the subcomponents reveal completely different local dynamics at the climatic, sociodemographic, and health levels. For instance, Brazil has a vulnerability of 0.110, Peru 0.109. However, Brazil’s vulnerability has increased compared to the synthetic AVI reference by Hazard and Exposure (+0.007) and Sensitivity (+0.003). Meanwhile, LoR has decreased its vulnerability by -0.002. Whereas in Peru, Sensitivity (+0.020) and LoR (+0.016) drive vulnerability in comparison with the AVI reference, and Hazard and Exposure (−0.029) decrease it.

In Colombia, the department with the highest vulnerability is Vichada (0.446), which is attributable mainly to its Sensitivity (+0.082), followed by its LoR (+0.080) and Hazard and Exposure (+0.078), compared to the synthetic AVI reference. Meanwhile, Quindio is the department with the lowest vulnerability (0.052). Hazard and exposure (−0.104), sensitivity (−0.036), and LoR (−0.015) contributed to the decrease in its vulnerability compared to the AVI reference. On the other hand, Caquetá has a vulnerability value of 0.236 and Atlantico of 0.232. In the first case, vulnerability is increased in contrast with the synthetic AVI reference by Hazard and Exposure (+0.015.), LoR (+0.007) and Sensitivity (+0.006). Whereas Atlantico’s vulnerability depends mainly on Hazard and Exposure (+0.071) and decrease by LoR (−0.007) and Sensitivity (−0.006). Additional information and data regarding the three AVI components contributions are available in the Supplementary material.

### Qualitative assessment

Experts showed strong supportive consensus (median ≥ 4, IQR ≤ 1) on the relevance criterion across all AVF dimensions, and on the representativeness criterion for Hazard, Exposure, and Sensitivity. All boxplots related to the survey answers are shown in Supplementary Figure 6. The inductive coding, shown in Figure 5, highlighted that resilience should also include the capacity of communities and people to adapt. Therefore, the name of this component was adjusted to Health system lack of resilience according to experts’ suggestions (Expert-ID 16). Additionally, for LoR and Sensitivity, there was a call to consider a more specific operationalization to arbovirus transmission. Also, the word “sensitivity”, might be confused with the concept of “susceptibility” or might be understood “as a condition of the individual” (Expert-ID 14); suggestions included orienting the name of the component towards “sociodemographic moderation” and including factors such as population immunity, water, and waste management. The definition of hazard revealed ambiguity about the interpretation of who the adverse agent is (the mosquito or the arbovirus). And finally, Exposure definition showed “suitability” as a confusing term, as it can be reductionist by assessing “climate suitability” alone.

**Fig 5.**
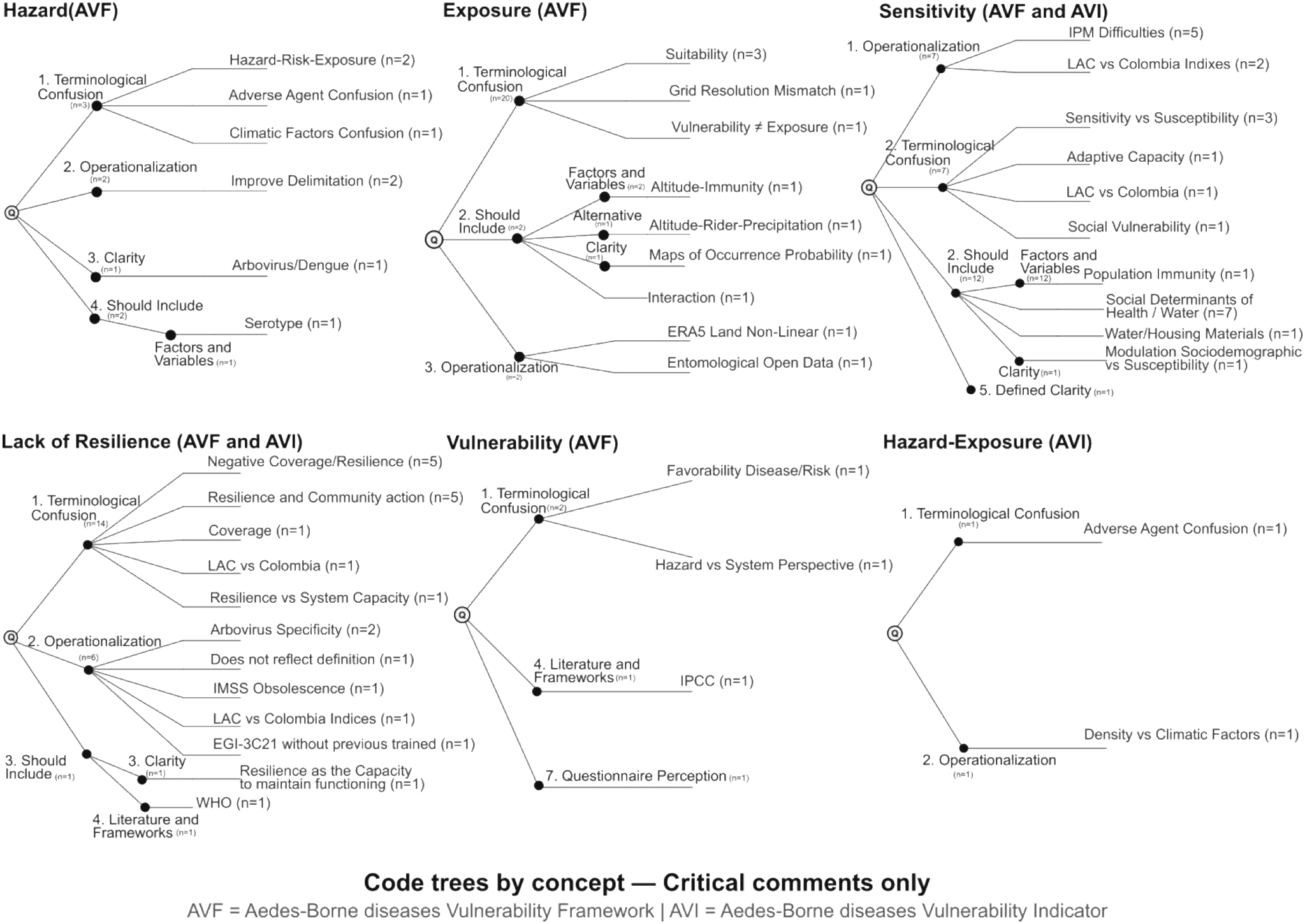
Inductive coding and qualitative analysis of the Expert Committee feedback. Qualitative inductive coding tree concerning expert’s discrepancies and suggestions by each *Aedes*-borne vulnerability framework (AVF) and AVI components

Regarding the data sources, ERA5Land received the highest trust, followed by the DANE and the INS, as seen in Supplementary Figure 7. The WHO´s UHC was the least trusted source, alongside the World Bank’s MPHR. And regarding the weighting scheme, we identified four response trends (Supplementary Figure 8): those who assigned a higher weight to the p-Index P; those who agreed with an equal distribution of weights; those who weighted social factors higher; and those who considered that the indicator should feature context-specific weights tailored to diverging localities. Ultimately, we determined that the AVI-E obtained sufficient endorsement to serve as the selected weighting scheme. Nevertheless, for future iterations of the AVI, a formulation featuring independent Hazard and Exposure components is encouraged, under which an equitable weighting scheme would assign a score of 0.25 to each of the four components.

Experts feedback categorized the potential applications of the AVI into three main domains (Supplementary Figure 9): operational use, by aiding decision-makers in prioritizing interventions, communicating spatial risk, and advocating for investments in sanitation and social determinants of health; evidence and research, by enabling cross-regional comparisons, tracking temporal trends, and providing a baseline for field studies; and strategic alignment, by offering seamless integration into regional public health frameworks (such as the PAHO/WHO EGI-Arbovirus 2026–2035 strategy) and long-term climate adaptation planning.

## Discussion

The validation between AVI and DALYs rate indicates a positive alignment between country rankings of AVI and disease burden over time, with a higher correlation at the national level in LAC than at the departmental level in Colombia. In the LAC region, the highest levels of vulnerability are found in Central America and the lowest in the Southern Cone. In Colombia, the highest AVI levels are found primarily in departments of the Amazon and Caribbean regions, and the lowest in departments of the Andean region. Vulnerability heterogeneity was observed despite similar climate patterns among neighboring regions, arising from variations in sociodemographic and health system characteristics, mainly in environments with limited access to basic services and public health systems with insufficient resources or capacity to prevent and respond to disease outbreaks (40,41). These aspects are reflected in the differential contribution of the AVI components, such as hazard and exposure, sensitivity, and health system lack of resilience dimensions. Moreover, the integration of qualitative and quantitative assessments within AVI enabled the refinement of the conceptualization of vulnerability and its constituent elements (see Supplementary Table 2). These assessments also allowed methodological adjustments aimed at enhancing the application and reproducibility of the AVI.

It is important to recall that regarding the Hazard dimension, the mosquito viral suitability (Index P) is particularly useful in epidemiological settings with limited surveillance, while remaining well suited for data-scarce regions due to its minimal data requirements (24). Nevertheless, high Index P values merely indicate favorable climatic conditions for dengue circulation, as non-climatic drivers like herd immunity, human behavior, and vector density ultimately dictate actual incidence (42). And to recall that exposure, on the other hand, is not estimated numerically in this study; instead, it is assumed that more populated pixels provide more breeding sites for mosquitoes.

This nuance is reflected in the empirical matching rates between the Hazard and Exposure component (p-Index P) and the dengue incidence anomalies, as observed in Supplementary Figure 2. When evaluating overall consistency across all years, national-level agreement was significant in only three countries (Barbados, Panama, and Nicaragua, with 68% to 72%, p ≤0.054), and the matching rate only during years with positive anomalies of the p-Index P resulted in no significant rates in any country. However, when evaluating the matching rate during years with negative anomalies (co-occurrence of low p-Index P and low incidence), the median rate was 71.4%, with nine countries of the LAC region showing significant alignment p<0.05), and three countries with moderate significance (p=0.0898). This behavior supports the ability of the p-Index P to interpret that unfavorable climate conditions consistently prevent major dengue outbreaks in these countries.

Compared to other vulnerability indicators and assessments in LAC, such as MoRI and IBD assessment (18) (19), the AVI incorporates a broader sociodemographic and sanitary perspective. However, differences in conceptual frameworks, methodologies, and geographic coverage limit direct comparisons between the indicators among countries. In Colombia, at the subnational level, local studies such as MinSalud Arbovirus vulnerability assessment and IVM (21,40) and the AVI showed similar vulnerability patterns in the northeastern Pacific, southeastern Amazon, and central Andean regions of Colombia. Nevertheless, the AVI indicates higher vulnerability in the northwestern Caribbean and eastern Orinoquia regions and addresses data gaps across much of the Amazon region. Additionally, AVI provides a more extensive timeframe for analysis while incorporating a more comprehensive approach to health, as it does not focus solely on health insurance metrics; and a more informed assessment of climate suitability for mosquitoes.

Despite the generally positive alignment between AVI country classifications and disease burden in the LAC region and Colombian departments, discrepancies were observed in countries such as Haiti and Bolivia, which on average ranked in Q4 and Q3 for vulnerability and Q1 and Q2 for disease burden, and in Colombian departments such as Choco, Atlantico, and Cordoba, which ranked in Q4, Q3, and Q4 for vulnerability and Q2, Q1, and Q2 for disease burden, respectively. In addition to factors that are not accounted in the AVI, such as immunological, human growth and migration, or particular increase in breeding sites and therefore vector abundance, this phenomenon can be plausibly attributed to the fact that DALY calculations are highly dependent on the quality of case reporting, which is, in turn, determined by the capacity of the health system and the socioeconomic resources available in a region to conduct adequate epidemiological surveillance. While regions with low levels of AVI and higher levels of disease burden such as Costa Rica (AVI Q1 and dengue burden Q2) in the LAC region and Huila, Tolima and Meta in Colombia (AVI Q2 and dengue burden Q3 and Q4 in the last two) may be due to the influence of factors such as imputation requirements, population immunity and serotype changes, which are outside the scope of AVI due to limitations in data availability. Furthermore, the differences observed between the vulnerability quartiles (Q3 and Q4) and the disease burden quartile (Q2) in departments such as Putumayo, Caquetá, Guainía, Guaviare, Vaupés, and Vichada may be due to the fact that Colombia’s disease burden calculation, as determined by the authors, uses only the epidemiological surveillance data available in national databases. This calculation does not include adjustments for underreporting or estimates of chronic fatigue syndrome secondary to dengue. These aspects are included in the IHME’s disease burden calculations. This may result in lower disease burden estimates in these areas.

Finally, it must be mentioned that AVI’s performance is limited due to factors such as data availability, which necessitates data imputation; the use of constant population rasters from 2020 onward for p-Index P weighting; or the lack of *Ae. albopictus* and other *Aedes*-borne diseases integration in the analysis. Data availability also limited the inclusion of ethnic or indigenous households, which limits the AVI’s performance, especially in departments with higher AVI levels. Data constraints also restricted the establishment of the average lag between p-Index P and dengue incidence at national level for LAC region, and we were able to determine it only at the subnational level in Colombia with an average lag of 1.74 months (±1.9 months) (refer to Supplementary Figure 3). Furthermore, given that the findings of this study represent population-level trends and considering the marked internal and external heterogeneity among the analyzed regions, it is essential to refrain from extrapolating these results to individual cases to avoid ecological fallacy. Accordingly, the incorporation of prospective efforts to enhance the availability of data on vector distributions and population dynamics, as well as on population immunity, serotypes change and vaccination status, will enable a more exhaustive epidemiological analysis and might improve the performance of AVI.

## Conclusions

The *Aedes*-borne vulnerability indicator (AVI) provides an estimate of susceptibility to an increase in the disease burden of *Aedes*-transmitted diseases, mainly dengue. The distribution of AVI quartiles at the national and subnational levels exhibits patterns similar to the distribution of dengue burden quartiles in the LAC countries, as well as in Colombian departments. Vulnerability was validated with DALYs rate, which also accounts for the mortality associated with the disease. Therefore, AVI indicator enables a comprehensive, multidisciplinary analysis of a region’s vulnerability to dengue.

The AVI methodology allows to disaggregate vulnerability into its individual dimensions rather than relying on a single global score. This multidimensional perspective reveals local internal dynamics, explaining regions with similar overall scores may require entirely different intervention strategies. By identifying which specific dimension has the greatest impact, AVI could be used as a complementary public health tool for authorities to identify priority areas for local improvement.

Finally, in alignment with the expert’s feedback, we envision the AVI as a screening tool for strategic planning, baseline estimation, and territorial stratification of underlying vulnerability drivers. However, transitioning such frameworks into dynamic early warning systems or real-time outbreak forecasting tools will strictly require sustained open-access sharing of detailed data such as entomological surveillance and population-level immunological data, including seroprevalence and serotype-specific antibody profiles. Ultimately, by acknowledging these operational boundaries we aim to encourage stakeholders to use the AVI as a screening and stratification tool.

## Data Availability

Code for analyses and figures are available on https://github.com/juan-umana/aedes_vulnerability_indicator Data is available at the supplementary material

## Acknowledgments

The authors would like to thank the expert committee consulted during the evaluation of the indicator for their time, valuable feedback, and insightful suggestions, as well as for sharing their perspectives on its potential future applications. The authors gratefully acknowledge the contributions of the following experts, listed in no particular order: Rayana Santos Araujo Palharini, Alexandra Judith Caycedo Sabarain, Carles Milà, Adrià San José, Johannes Elsas, Yasna Palmeiro Silva, Lenis Enrique Urquijo Velásquez, Jose F Valderrama V, Camila Llerena, Monica Pinilla Roncancio, Edwin Daniel Armenta Velasquez, Mauricio Javier Vera Soto, Jose Luis San Martin Martinez, and Mercy Borbor C. Additionally, we express our gratitude to Stefan Flasche for his constructive feedback during the development of this work.

## Funding

No external funding.

## Conflicts of Interest

None of the co-authors declared a conflict of interest.

## Declaration of Generative AI

According to the GAIDeT taxonomy (2025), the following tasks were delegated to GAI tools under full human supervision: code optimization, data visualization, and proofreading. The GAI tool used was: GPT-5.6 and Gemini 3.6. Responsibility for the final manuscript lies entirely with the authors. GAI tools are not listed as authors and do not bear responsibility for the final outcomes.

## Author’s Contribution

Conceptualization: JDUC, ALTT

Literature review (social factors): ALTT

Estimation of the Population-weighted Mosquito Viral Suitability: JDUC

Sociodemographics and sanitary data cleaning and merging: ALTT

Data access and verification: ALTT, JDUC, JMT, DI

Formal analyses: JDUC, ALTT

Qualitative assessment: MDV, JDUC, ALTT, SMC

Estimation of housing deficit: JMT, DI

Estimation of DALYs rate in Colombia: ALTT

Supervision: MSV

Writing – original draft: JDUC, ALTT

Writing – review & editing: MSV, TZ

## Code repository

Code for analyses and figures are available on https://github.com/juan-umana/aedes_vulnerability_indicator

## SUPPLEMENTARY MATERIAL

### Introduction

As previously explained in the manuscript, the process of constructing the *Aedes*-borne indicator (AVI) required multiple methodological steps. Below, you will find supplementary information on the vulnerability framework and the methodology used to calculate the P-index (P), as well as the methodologies used to calculate the housing deficit and the burden of disease for dengue in Colombia from 2010 to 2016 and 2010 to 2023 respectively. You can also find information about the expert committee for the qualitative evaluation and the data available for download.

### Frameworks used for conceptualization of vulnerability

**S1 Fig.**
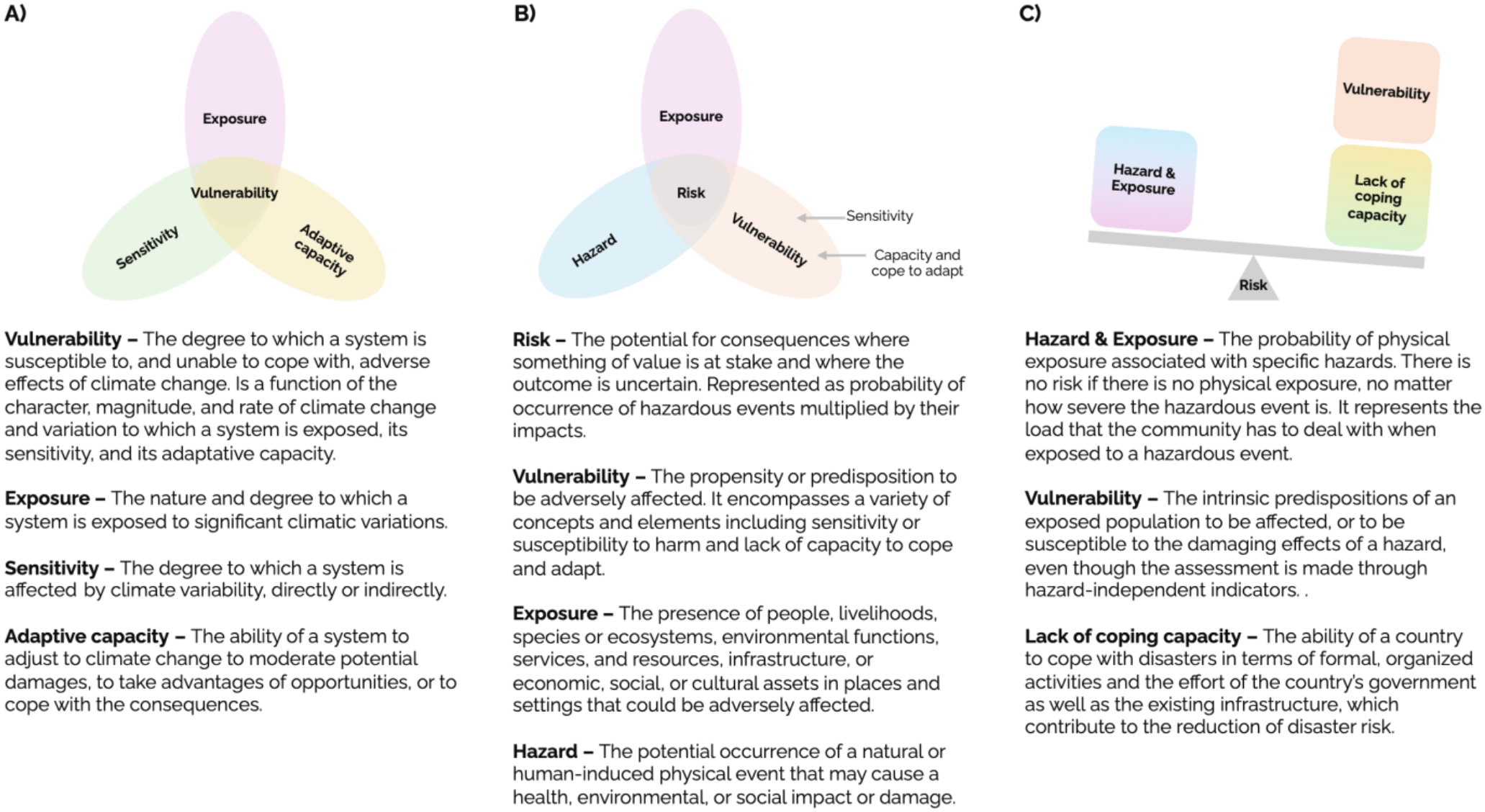
Conceptualization of current Vulnerability and Risk Assessment Frameworks. In this figure is possible to observe the prior theorical framework used for the conceptualization of vulnerability and the components and interactions of each one A) IPCC framework in 2007. B) IPCC framework since 2014. C) Current INFORM-CCRI framework.

## Supplementary methodological information for each AVI component

### Hazard and exposure components

#### Population weighted Mosquito Viral Suitability (p-Index P) measures exposure and hazard

The resulting p-Index P timeseries for LAC region (national scale) and Colombia (department scale) are available in the weighted_indexP_national_10k.csv and col_weighted_indexP_subnational.csv files.

The Index P is estimated from Equation 3, which includes four climate independent parameters: the human life span 1/*μ*^ℎ^; the per-bite transmission probability from infected human to mosquito, *φ*^ℎ→*V*^; the human infectious period, 1/*σ*^ℎ^; and the human incubation period, 1/*γ*^ℎ^. It also includes four climate dependent parameters, which vary as functions of humidity (*u*) or temperature (*t*): adult mosquito lifespan, 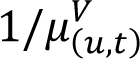 ; the extrinsic incubation period, 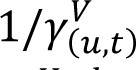 ; the daily biting rate, 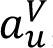; and the per bite probability of transmission from infected mosquito to human, 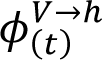.

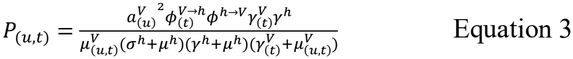

To calculate the p-Index P described above, monthly climate variables from ERA5-Land (2000–2024) at approximately ∼0.1° spatial resolution included mean 2m temperature and dew point, from which relative humidity was derived using the August–Roche–Magnus equation. Population density data from WorldPop at 1 km resolution (2000–2020) were Latin America region, with 2020 estimates held constant through 2024 to align with the temporal coverage of the climate data. Annual values were subsequently normalized using the minimum-maximum method, with 0 as the minimum value and 5.15 as the maximum value, considering the global maximum value for the Index P reported in the literature (42). For the subnational analysis in Colombia, the Archipelago of San Andrés, Providencia, and Santa Catalina were excluded because its geographic extent could not be adequately represented at the spatial resolution of the analysis.

### Additional results of p-Index P

**S2 Fig.**
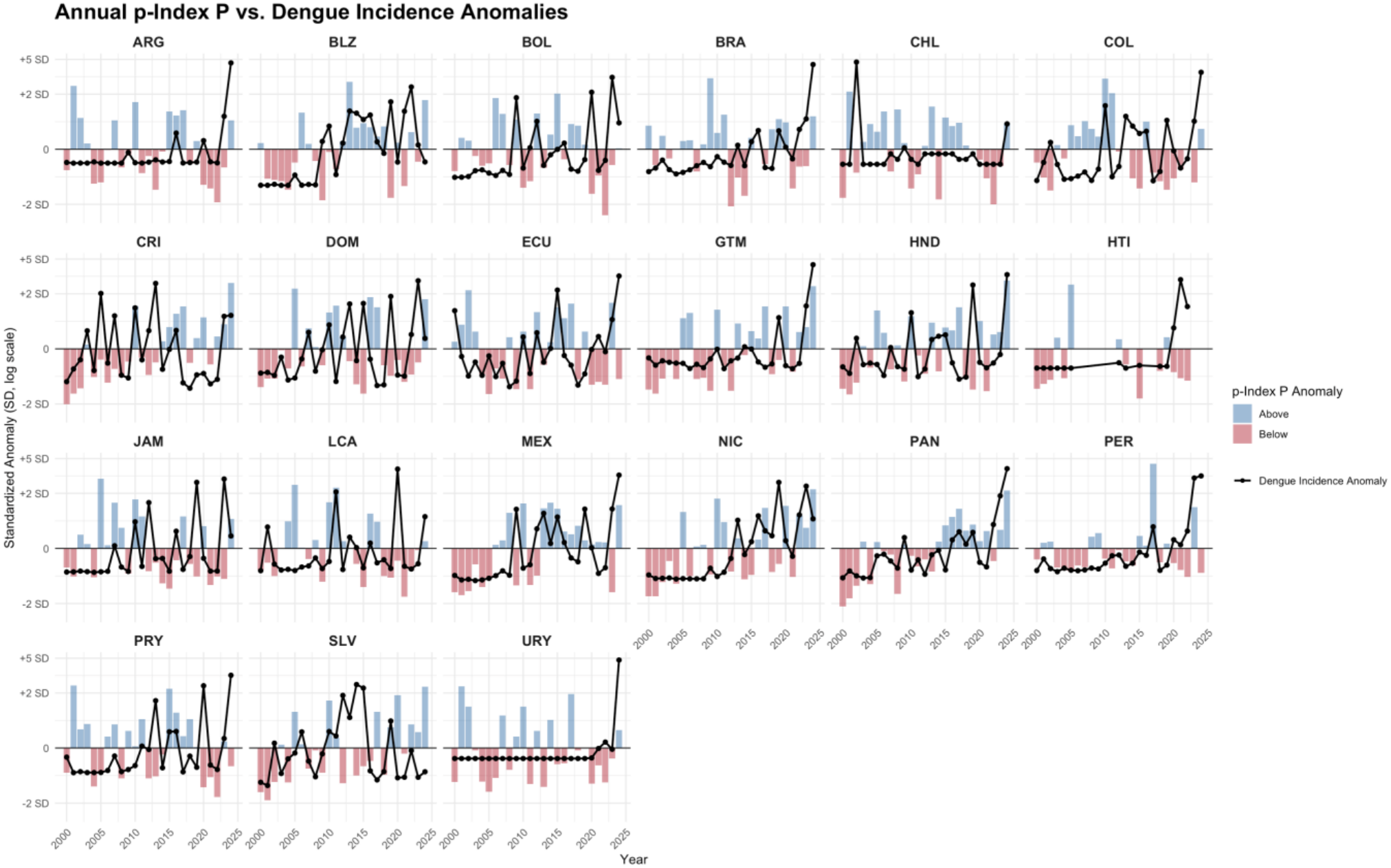
Anomalies found in the annual comparison of Annual p-index P and dengue incidence in LAC region. The concordance in the directionality of the annual anomalies of the p-Index P and the dengue incidence indicates that each exhibits the same sign of anomaly.

A one-tailed binomial test performed on the sign congruence of annual anomalies was done, assessing the observed proportion of years in which both variables (p-Index P and dengue incidence) shared the same anomaly direction. When evaluating all years at the same time, matching rate was significant only for three countries (Barbados, Panama, and Nicaragua, with 68% to 72%, p ≤0.054). On the other hand, evaluating the matching rate during years with positive anomalies of the p-Index P resulted in no significant rates in any country. However, when evaluating the matching rate during years with negative anomalies of the p-Index P, Uruguay (93.3%), Panama (91.7%), Chile (90.9%), Argentina (86.7%), Barbados (85.7%), Guatemala (85.7%), Ecuador (83.3%), Nicaragua (76.9%), and Peru (75%) showed significant alignment (p<0.05); Costa Rica, Jamaica, and Saint Lucia showed a moderate rate with moderate significance (71.4%, p=0.0898); and non-significant matching rates in the other countries still showed values higher than 50% (70% in Brazil and Haiti, 69.2% in Bolivia and El Salvador, 68.8% in Dominican Republic, 66.7% in Honduras, 64.3% in Colombia, 61.5% in Cuba, 58.3% in Belize, and 53.3% in Venezuela). This behavior supports the ability of viral suitability to interpret that unfavorable climate conditions consistently prevent major dengue outbreaks in these countries.

**S3 Fig.**
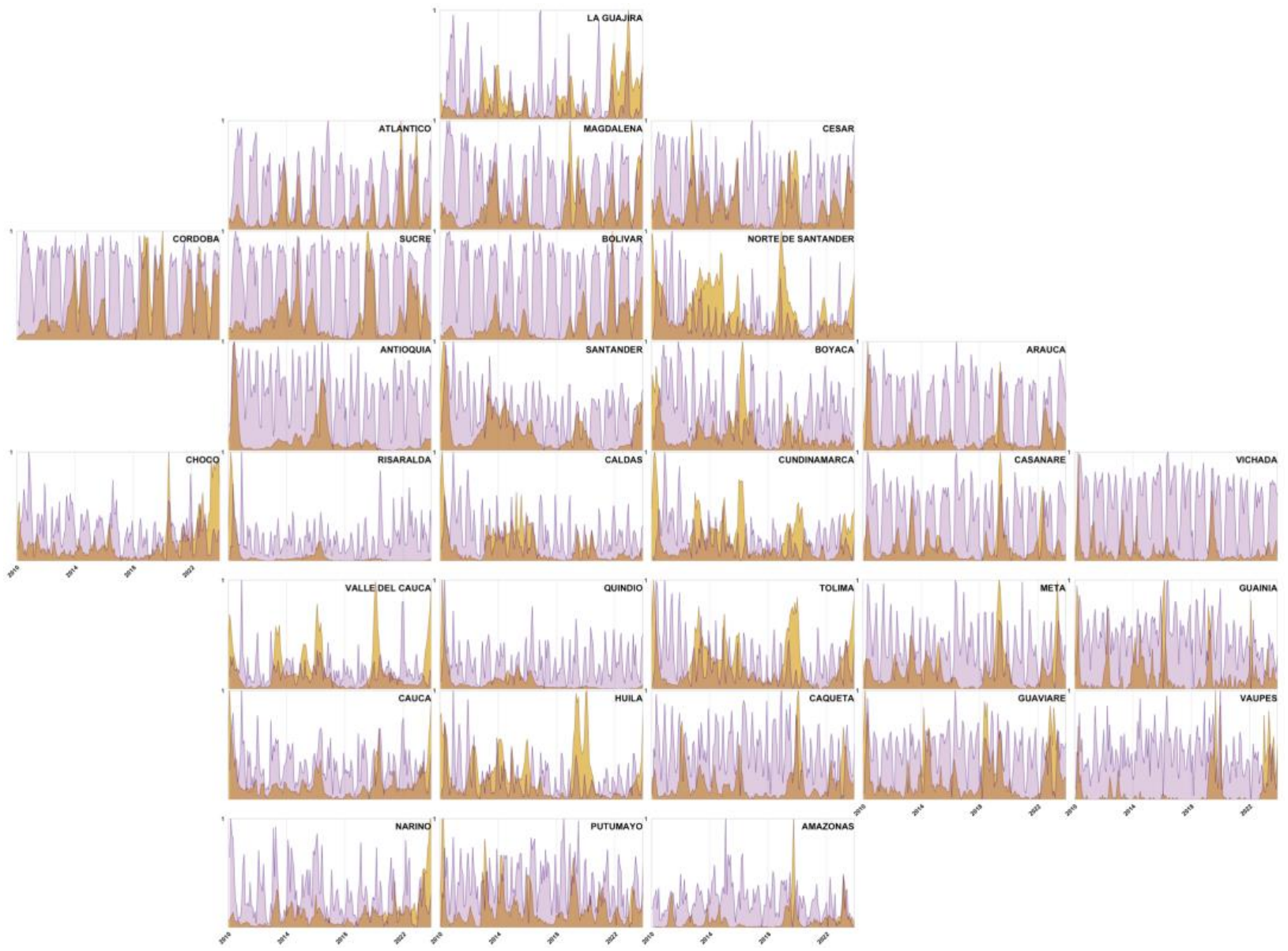
Dengue time series for each Colombian department, arranged geographically from La Guajira and Caribbean at the top to Amazonian departments at the bottom, covering 2010-2023.

Panels overlay two curves, purple and orange, likely representing observed and predicted incidence, enabling regional comparison. Departments like La Guajira, Norte de Santander, Tolima, Huila, and Valle del Cauca exhibit frequent high outbreaks, while Vichada, Guainía, Vaupés, and Amazonas have lower, sporadic incidence. The layout reveals considerable spatial and temporal heterogeneity, with periods of synchronized peaks across neighboring regions.

### Sensitivity and Health system Lack of Resilience components

The Multidimensional Poverty headcount ratio (World Bank) (% of population) and Universal Health Coverage service on infectious disease sub-index data used in the sensitivity and lack of resilience components for the LAC region, respectively and Housing deficit indicator and Lack of health used in the Sensitivity and Health system Lack of resilience components for Colombian departments are available in mphr_uhc_inf.xlsx and Colombia_housing_def_health.xlsx files.

Additional information on the amount of imputed data for each variable per temporal and spatial unit is available in AVI_imputed_info_LAC.xlsx and AVI_imputed_info_Colombia.xlsx files.

#### Sensitivity component

The sensitivity component for Colombia used data on the housing deficit during 2010 to 2023. However, due to limitations in the temporal coverage of the housing deficit data, the authors calculated the housing deficit in Colombia at the departmental level for the years 2010 to 2016, as described below.

#### Calculation of The Housing Deficit estimation for Colombia during 2010 to 2016

The housing deficit describes the negative balance between the total supply of adequate housing (housing stock) available in a city, territory, region, or country, and the housing needs of its population. The housing deficit consists of two components: the quantitative deficit and the qualitative deficit. The quantitative deficit identifies households living in dwellings with structural and spatial deficiencies and, therefore, the need to add new housing to the total housing stock of the country, city, or region so that there is a one-to-one ratio between the number of adequate dwellings and the households requiring housing. On the other hand, the qualitative deficit identifies households living in dwellings with non-structural deficiencies that require improvements or adjustments to achieve adequate living conditions.

The housing deficit is calculated based on censuses and household surveys. We used the results of the National Administrative Department of Statistics (DANE) annual quality-of-life survey and its 2020 housing deficit methodology to calculate the housing deficit for 2010-2016. The housing deficit results exclude households living in ethnic or indigenous dwellings according to DANE´s methodology.

The resulting housing deficit estimations for 2010-2016 annual quality-of-life survey (ECV) microdata was extracted using socio4health Python package (available in PyPI) from the open data available on the DANE website. To process this microdata, we merged the different sub-tables (CSV files) into a single Dask data frame and then filtered the data to retain the columns required for calculating the housing deficit.

The unit of analysis was the household, identified by the *DIRECTORIO* variable. A household was classified as having a housing deficit if it met at least one of the conditions for a quantitative or qualitative housing deficit.

We used the following DANE´s definitions for qualitative and quantitative housing deficit. Definitions and methodologies were consulted from:

https://unhabitat.org/sites/default/files/download-manager-files/D%C3%A9ficit%20habitacional.pdf https://www.dane.gov.co/files/investigaciones/deficit-habitacional/Boletin-tec-deficit-hab-2021.pdf https://www.dane.gov.co/files/investigaciones/deficit-habitacional/Boletin-tec-deficit-hab-2021.pdf

#### Quantitative housing deficit

***1. Inappropriate exterior wall material.*** The predominant material of the exterior walls corresponded to one of the codes for variable P4005: 5 (rough wood, boards, or planks), 7 (bamboo, cane, mats, or other plant material), 8 (zinc, fabric, coal, tin cans, scrap, or plastic), or 9 (dwelling without walls).
***2. Cohabitation.*** Identified when the number of households sharing the same dwelling exceeded the threshold established for the area of residence. In municipal capitals *(CLASE = 1)*, dwellings with three or more households were in this category. In populated centers and scattered rural areas *(CLASE ∈ {2, 3}),* dwellings with two or more households were in this category.
***3. Mitigable overcrowding.*** For municipal capitals and populated centers, a household was considered overcrowded when the ratio of the number of household members to the number of bedrooms was greater than four (Equation 4):

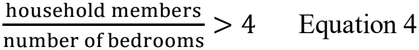

This figure was calculated only when the number of bedrooms (P5010) was not zero. The number of household members was obtained from P205 or *CANT_PERSONAS_HOGAR*, depending on the availability of the variable in each year.

***4.* Inappropriate housing type.** This condition was considered when the housing type corresponded to code 5 (other) in variable P4000 or P1070, depending on the structure of the corresponding file.

#### Qualitative housing deficit

***1. Inappropriate flooring material.*** The predominant flooring material corresponded to code 7 of variable P4015, associated with dirt or sand floors.
***2. Lack of connection to the water supply system.*** For municipal capitals, a lack of connection to the water supply system was considered when P8520S5 was 2. For populated centers and scattered rural areas, this condition was identified when P8530 ∈ {4, 5, 6, 9, 10}.
***3. Lack of electricity service.*** This condition was present when the code for variable P8520S1 was 2.
***4. Lack of garbage collection service.*** In municipal capitals, this condition was considered present when P8520S4 was 2.
***5. Deficiencies in sanitation services.*** In municipal capitals, this condition was identified when P8520S3 was 2. This category includes dwellings without a sewer connection or with sanitation systems connected to a septic tank, without a connection, with an outhouse, with direct discharge into water sources, or without sanitation services.

For populated centers and scattered rural areas, this condition was considered when P8526 or P8525 took any of the values {2, 3, 4, 5, 6}, corresponding to a toilet connected to a septic tank, a toilet without a connection, an outhouse, a pit latrine, or the absence of sanitation services.

***6. Mitigable overcrowding in rural areas.*** In sparsely populated rural areas, a household was considered overcrowded when the ratio of the number of household members to the number of bedrooms was greater than two (Equation 5):

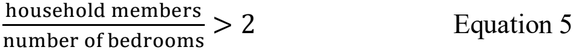

***7. Inappropriate location for food preparation.*** In municipal capitals, this condition was considered when P8532 or P764 took any of the codes 2, 4 or 5, corresponding to food preparation in a room also used for sleeping, in a dining room without a sink, or in a patio, hallway, pergola, or outdoor space. In populated areas and scattered rural areas, this condition was considered when P8532 or P764 took any of the codes 2 or 4, corresponding to food preparation in a room also used for sleeping or in a dining room without a dishwasher.

The weighting was performed using each household’s expansion factor the 2018 census (*FEX_C_2018*), which allows the sample results to be applied to the target population. For each deficit category, the factor was multiplied by an indicator variable that took the value of one when the household met the corresponding condition and zero otherwise. Weighted values were summed by department and deficit category, and percentages were calculated using the sum of the expansion factors for all households as the denominator.

## Health system Lack of resilience component

### Colombia

Since there is no single indicator in Colombia comparable to the Universal Health Coverage (UHC) on infectious diseases sub-index, the authors constructed a composite summary measure representing the interaction between potential and real access to health services and avoidable mortality for healthcare system in Colombia. We achieved this by calculating a Euclidean distance, as described below.

The potential healthcare access index (p-IASS), the real healthcare access index (r-IASS) and the mortality avoidable through health services (MESS) as Health system Lack of resilience component:

The p-IASS and r-IASS data during 2018 to 2022 and MESS data during 2000 to 2021 for Colombia (municipality scale) are available on the website of the National Institute of Health of Colombia (INS): https://www.ins.gov.co/Direcciones/ONS/comparaci%C3%B3n-%C3%ADndice-iass-vs-mess

In order to reflect the interaction among these three indicators of the Colombian health system and obtain a single value representing the Health system Lack of resilience (LoR), the Euclidean distance was calculated including all three indicators and setting 100 as the optimal value, since this is the maximum possible value for these indicators (Equation 6). The mathematical complement of the MESS (100 – MESS) was used to ensure that all variables were aligned in the same direction and have the same optimal value for all variables. The resulting value was weighted by the municipal population for each year, excluding areas not under municipal jurisdiction (Equation 7). Finally, the departmental value was obtained by summing the weighted municipal values of the equation 7 and dividing it by the total departmental population for each year (Equation 8).

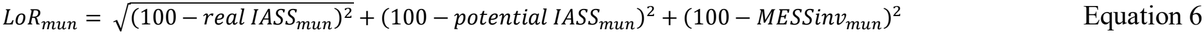

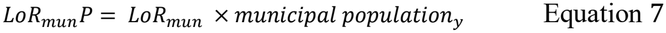

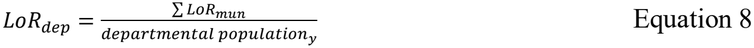

The departmental value of Health system Lack of Resilience was normalized using the minimum and maximum method, setting the minimum value to 0 and the maximum value to 173,205. The last one is the maximum theoretical value in the Euclidian distance. There, p-IASS, r-IASS, and MESS_inv_ have the worst theoretical value possible. That value is zero.

### Weighting complementary information

The following section provides further methodological information regarding the weighting strategy using quantile regression.

#### Weighting by quantile regression

We used the upper conditional quantile to characterize the contribution of AVI components under a high-incidence conditions. Rather than representing a biological maximum, these quantiles capture the upper portion of the conditional incidence distribution associated with a given combination of environmental and socioeconomic conditions. Using the quantile regression, expressed in Equation 9, we estimated the relative association of each component of the AVI (viral suitability, sensitivity, and resilience) with dengue incidence and used these estimates to derive the components weights for AVI-Q.

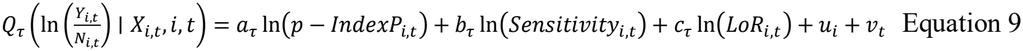

Where *Y_i_*_,*t*_ and *N_i_*_,*t*_ are the observed number of dengue cases and total population, respectively, in country *i* at time *t*; *Q_τ_*(⋅∣ *X_i_*_,*t*_) is the conditional quantile function at probability level τ (e.g., τ = 0.90 represents the 90th percentile of the conditional incidence distribution); and *a_τ_*, *b_τ_*, and *c_τ_* are the estimated quantile-regression coefficients associated with p-Index P, Sensitivity, and LoR, respectively. The terms *u_i_* and *v_t_* represent country- and year-specific random effects, respectively. No global intercept was included, ensuring that the AVI is determined exclusively by the multiplicative contribution of its three components.

Finally, the fitted coefficients *a_τ_*, *b_τ_*, and *c_τ_*. were extracted, and their absolute values were normalized to sum to one, providing the relative weight magnitude of each component in in the AVI. The direction assigned to each component was defined as a priori based on its conceptual relationship with underlying ABD vulnerability, rather than directly from the sign of the estimated coefficient. This distinction is particularly important for LoR, which was specified as a priori as positive relationship with vulnerability, consistent with the conceptual framework that lower health-system resilience increases underlying vulnerability. However, its estimated association with reported dengue incidence may differ in direction because stronger health systems may detect and report a greater proportion of dengue cases. Yearly dengue incidence was retrieved from (REF). All components were normalized prior to model fitting, including the viral suitability.

### Supplementary information for Quantitative assessment

Quantitative assessment was performed using Rank Agreement and Low-vulnerability consistency between the vulnerability quartile calculated using AVI and the dengue disease burden quartile. For the LAC region, disease burden data were obtained from the IHME. However, for Colombia, disease burden data at departmental level were not available for the entire study period; therefore, the authors calculated the dengue burden disease as described below.

#### Estimation of DALYs rate in Colombian departments during 2010 to 2023

The burden disease of dengue in Colombia was estimated using the Murray and López methodology, which is based on prevalence. Given that dengue is an acute illness, the mathematical prevalence of the disease was used. Estimates of post-dengue chronic fatigue and adjustments to correct for underreporting were not included. The calculation used the sum of years of life lost due to premature death (YLL) and years lived with disability (YLD) to determine the annual disability-adjusted life years (DALYs) for each subnational unit.

The study population included all Colombian people diagnosed with dengue, as well as those with suspected, probable, or confirmed dengue and severe dengue. It also included reported dengue-related deaths across all age groups recorded in SIVIGILA (Colombia’s Public Health Surveillance System) from 2010 to 2023. Records with incomplete data or for which it was not possible to determine the department of occurrence, were excluded.

YLLs were calculated as the product of the crude overall mortality rate by five-year age group for both sexes, using the standard age-specific loss function from the World Health Organization’s (WHO). The departmental population was obtained from the DANE (National Administrative Department of Statistics) departmental population projections for the given years. YLDs were estimated as the product of the crude prevalence rate for all age groups and the disability weight of 0.051 for dengue cases and 0.133 for severe dengue cases. Mathematical prevalence was calculated by multiplying the number of dengue and severe dengue cases by the respective disease durations (6 and 14 days), as reported in the GBD 2013 methodology for calculating the dengue disease burden.

The DALYs rate calculated annually for both sexes in each department were then standardized using the direct standardization method with the 2018 national population as the reference population.

The Subnational dengue burden in Colombia between 2010 to 2023 data is available in col_burden_dengue_.xlsx file.

### Supplementary material on the decomposition of AVI components

#### Contribution of components of the Aedes-Borne vulnerability indicator (AVI) for the LAC region and Colombian departments

The contribution of each vulnerability component was calculated using a Shapley value decomposition. First, the annual average of each component was calculated for each administrative unit analyzed, whether a country or department: Hazard&Exposure; Sensitivity; and Health system Lack of Resilience (LoR). Then, the synthetic regional reference AVI was calculated as the product of the three component averages (Equation 10). This value does not correspond to the arithmetic mean of the regional AVIs; rather, it represents the AVI derived from the regional averages of its components using the same aggregation structure as the indicator used to calculate the AVI.

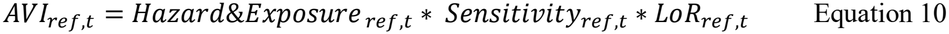

Subsequently, the marginal contribution of each component was calculated by considering all possible component permutations in the construction of the AVI. The marginal contribution represents the change in the reference AVI that results from substituting the value of a single component. Each permutation or substitution uses the reference values of each component as a reference point. These values are then replaced by the values of each component from the administrative unit under analysis while holding the other components constant.

The average marginal contribution of each component is obtained by calculating this change for each component in each year using different possible orders of substitution. The sum of these contributions is the Shapley value. Since the AVI is composed of three components, there are six possible permutations:

1. Hazard&Exposure → Sensitivity → LoR
2. Hazard&Exposure → LoR → Sensitivity
3. Sensitivity → Hazard&Exposure → LoR
4. Sensitivity → LoR → Hazard&Exposure
5. LoR → Hazard&Exposure → Sensitivity
6. LoR → Sensitivity → Hazard&Exposure

The Shapley decomposition for each component is the average of its marginal contributions across six permutations per year of the study. In other words, it is the average of the differences between the resulting AVI in each permutation and the reference AVI.

This methodology enables the distribution of the difference between the regional AVI and the reference AVI, regardless of the permutation order. The Shapley decomposition ensures that the sum of the three obtained contributions corresponds exactly to the vulnerability difference between the analyzed regional AVI and the synthetic reference regional AVI (Equation 11).

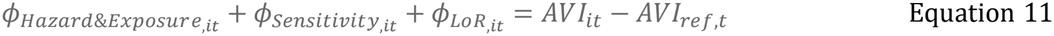

The Shapley decomposition generates positive or negative contributions. A positive contribution indicates that the component increases the AVI of the administrative unit under analysis relative to the reference AVI. A negative contribution indicates that the component reduces the AVI relative to the reference AVI.

Finally, to calculate the contributions for the study period from 2000 to 2024 in the LAC region and from 2010 to 2023 in Colombia, the average of the annual contributions for each component in each administrative unit analyzed was calculated. The average reference AVI is calculated as the average of the annual reference AVI.

The average AVI values for each country in LAC region and department in Colombia, as well as the contribution of each component into vulnerability and synthetic AVI regional reference are available in AVI_LAC_contributions.xlsx and AVI_COL_contributions.xlsx files.

**S4 Fig.**
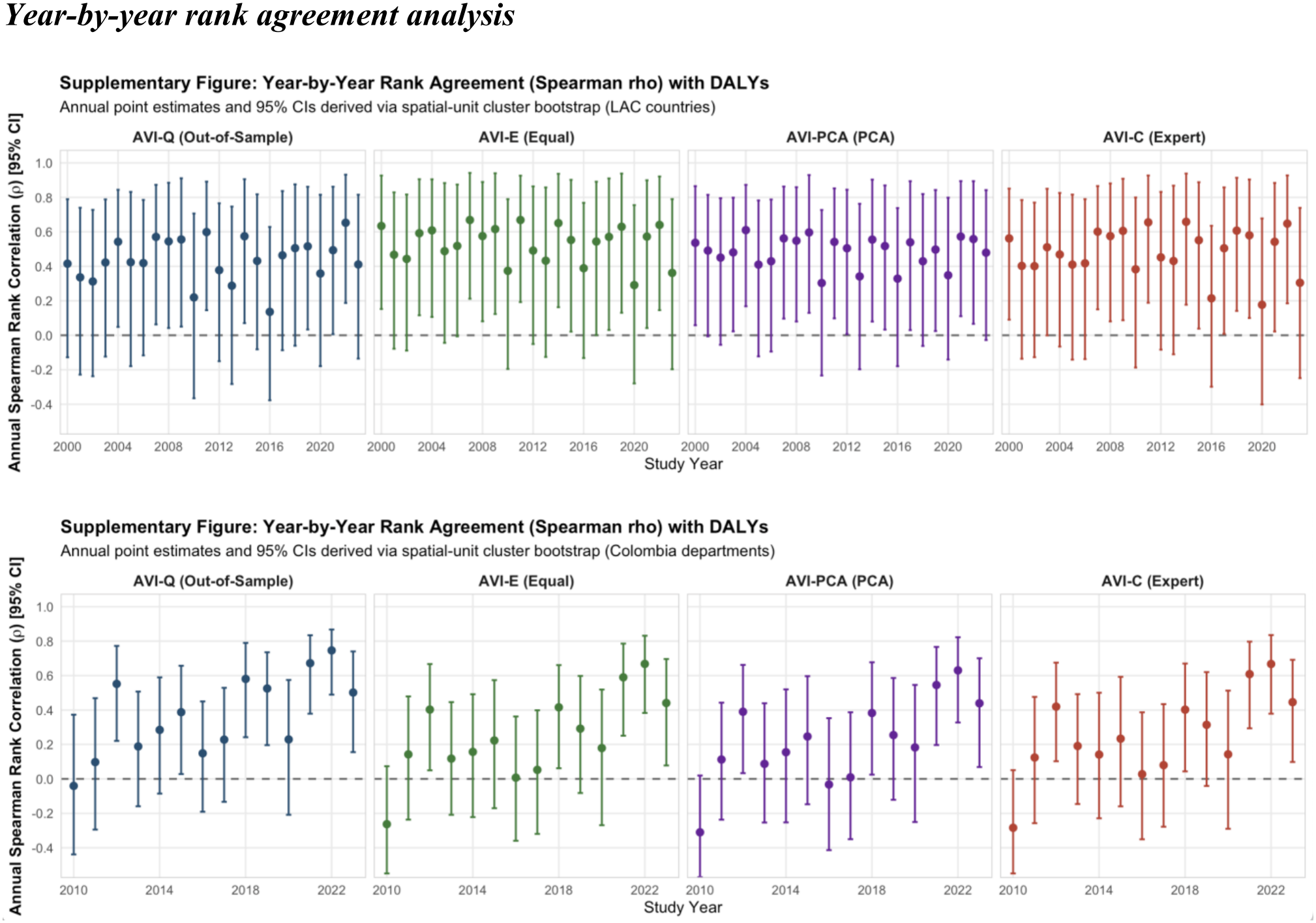
Year-by-year rank agreement (Spearman ρ) between AVI weighting schemes and dengue DALYs across national and subnational scales. Annual point estimates and 95% confidence intervals (horizontal error bars) derived via spatial-unit cluster bootstrap are shown for (A) Latin America and the Caribbean (LAC) countries (2000–2023) and (B) Colombian departments (2010–2023).

**S5 Fig.**
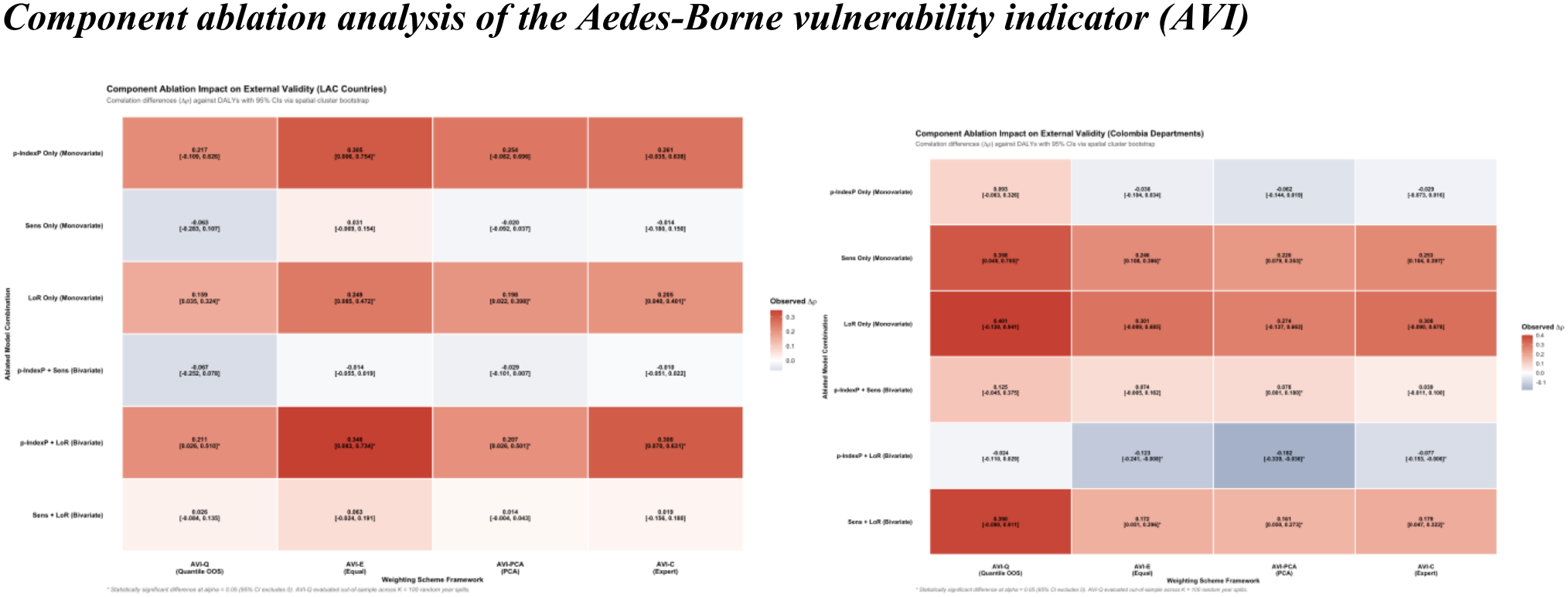
Component Ablation Across Regional (LAC) and Subnational (Colombia) Scales. Paired bootstrap resampling correlation differences (Δρ) against DALY rates (B=2,000, with 95% CIs) evaluating the full AVI trivariate structure against reduced mono- and bivariate sub-models across four weighting schemes. Positive Δρ values indicate correlation loss relative to the full model. Asterisks denote statistical significance at α=0.05.

## Supplementary material for Qualitative assessment

The following section presents supplementary information regarding the composition of the expert committee and the outcomes of the qualitative assessment.

**Table S1.** Members of the Expert Committee. The table lists the names, areas of expertise, institutional affiliations, and countries of expertise of the members of the expert committee. The names of experts who did not wish to have their names disclosed have been replaced with a general identifier.

| **Expert** | **Experience** | **Affiliation** | **Country/Region** |
|---|---|---|---|
| ID1 | Coordinator at the Public Health Planning Group | Ministry of Health and Social Protection | Colombia |
| Rayana Santos Araujo Palharini | Faculty Member, Department of Risk Prevention and Environment | Universidad Tecnologica Metropolitana | Chile |
| ID2 | Public health expert specializing in epidemiology, tropical medicine, and health research | Academia Nacional de Medicina | Colombia |
| Alexandra Judith Caycedo Sabarain | Director Epidemiology and Demography | Ministry of Health and Social Protection | Colombia |
| ID3 | International Advisor for Disease Prevention, Control and Elimination, and Environmental Determinants of Health | Retired, PAHO/WHO | Dominican Republic, Peru, Nicaragua, Colombia. |
| Carles Milà | Machine learning, statistics, Earth observation, and environmental modeling for epidemiology | Barcelona Supercomputing Center – Global Health Resilience (GHR) group | Spain |
| Adrià San José | Climate–health modeling, policy-relevant evidence for climate-sensitive diseases | Barcelona Supercomputing Center – Global Health Resilience (GHR) group | Spain |
| Johannes Elsas | Strategic Lead – Health and Wellbeing | International Federation of Red Cross and Red Crescent Societies (IFRC) | Americas Region |
| Yasna Palmeiro Silva | Global health researcher specializing in climate change, population health, and public health policy | Instituto de Datos y Evidencia para Clima y Salud (IDECS).<br>Institute for Global Health, University College London. | Chile, UK.<br>Latin America and the Caribbean |
| Lenis Enrique Urquijo Velásquez | Professor in Public Health and Epidemiology | Universidad El Bosque | Colombia |
| Jose F Valderrama V | Disease prevention, healthy ageing, and public health technologies | Department of Global Public Health & Bioethics Julius Center for Health Sciences and Primary Care, University Medical Center Utrecht, Utrecht University | The Netherlands |
| Camila Llerena | Climate change, environmental health, and public health research | Centro Latinoamericano de Excelencia en Cambio Climático y Salud | Perú.<br>Latin America and the Caribbean |
| Monica Pinilla Roncancio | Disability, poverty, health inequalities, and health economics | Universidad de los Andes | Colombia |
| Edwin Daniel Armenta Velasquez | Programme, Operations and Public Health Coordinator | International Federation of Red Cross and Red Crescent Societies (IFRC) | Colombia |
| Mauricio Javier Vera Soto | Coordinator of the Endemic-Epidemic Diseases Management Group | Ministry of Health and Social Protection | Colombia |
| Jose Luis San Martin Martinez | International Advisor on Dengue and Arboviral Diseases | Retired, PAHO/WHO | The Americas Region |
| Mercy Borbor C. | Climate change, climate and health, urban vulnerability, and disaster risk reduction | Centro Internacional del Pacifico para la Reduccion de Riesgos de Desastres (CIP RRD) de la Escuela Superior Politecnica del Litoral (ESPOL). | Ecuador.<br>Latin America and the Caribbean |

**S6 Fig.**
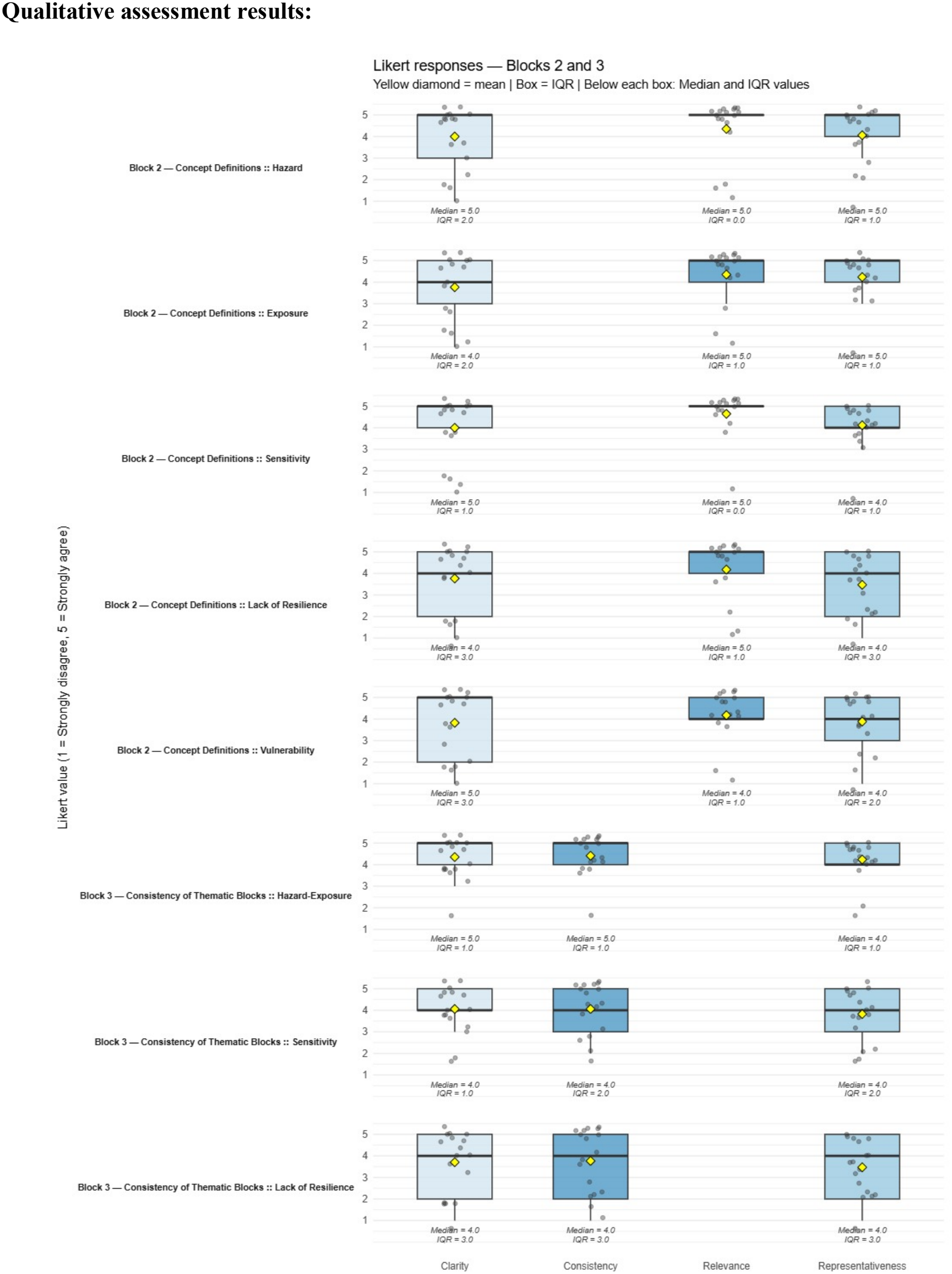
Distribution of the Expert Committee answers regarding Clarity, Consistency, Relevance and representativeness of the AVF dimensions and AVI components. These box plots present the values obtained by the committee of experts for each block of the qualitative evaluation.

For the AVI, the Hazard–Exposure (p-Index P) component showed strong supportive consensus across consistency, representativeness, and clarity (median ≥ 4, IQR = 1 in all three). In contrast, Lack of Resilience was the most contested component, with IQR = 3 in five of the six assessed criteria. Hazard and Exposure were concepts in which clarity showed moderate dispersion (IQR = 2); while Vulnerability clarity (median = 5, IQR = 3) and Hazard clarity (median = 5, IQR = 2) combined a high median with a high IQR.

**S7 Fig.**
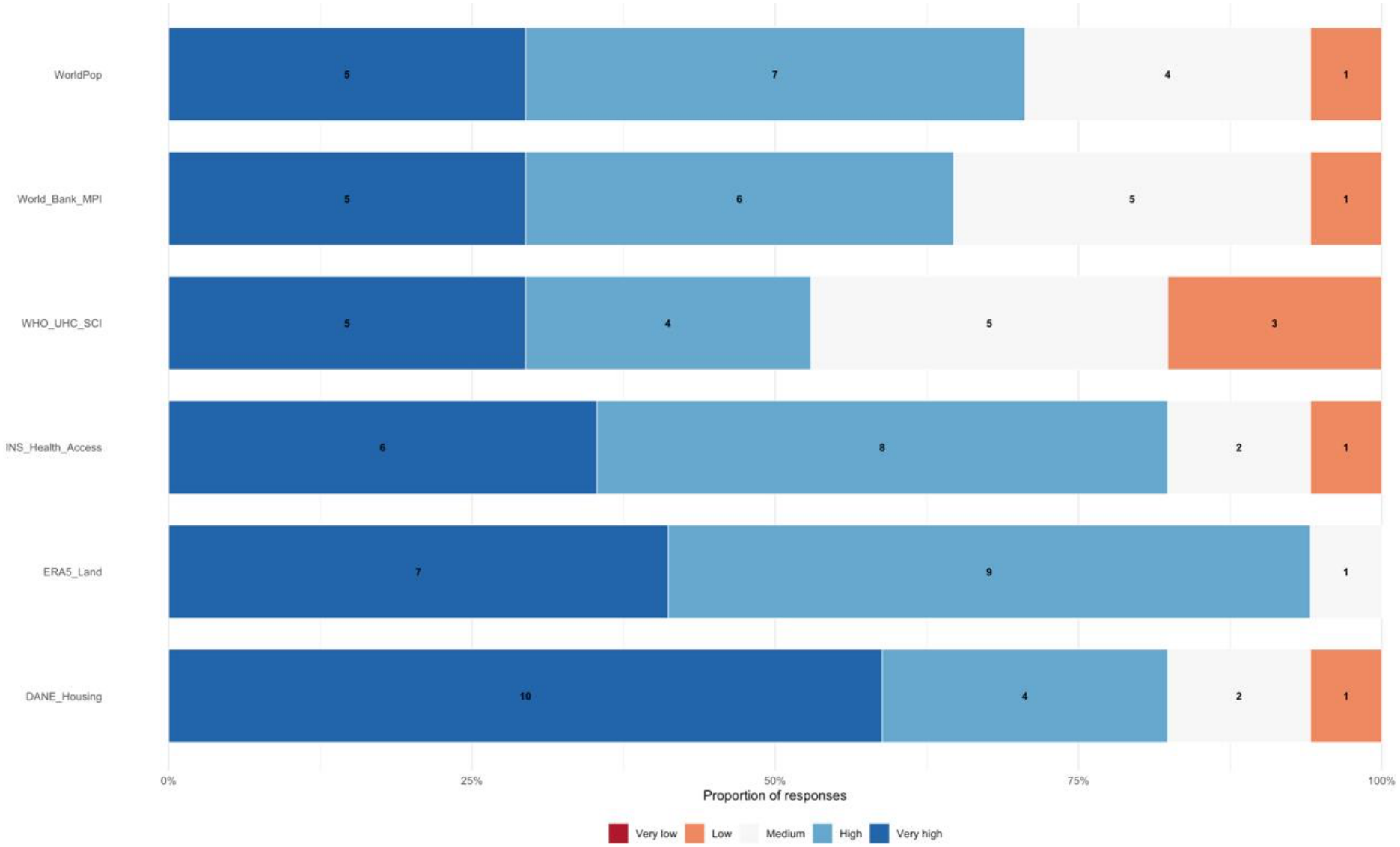
Distribution of the Expert Committee answers regarding the trust in the data sources used in the AVI components. This figure shows the number of experts who assessed the reliability range of each data source.

The sources used to obtain data for each of the AVI components were generally rated as trustworthy by the committee of experts. The highest-rated sources, in descending order of consensus values were ERA5-Land for temperature and dew point (mean 4.36), the National Administrative Department of Statistics (DANE) in Colombia for housing deficit (mean 4.21), the National Institute of Health (INS) in Colombia for indicators of actual and potential access to health services and mortality avoidable through health services (mean 4), WorldPop for population density (mean 4), the World Bank for the Multidimensional Poverty Index headcount (mean 3.93), and the World Health Organization for the Universal Health Coverage (UHC) on infectious diseases sub-index.

**S8 Fig.**
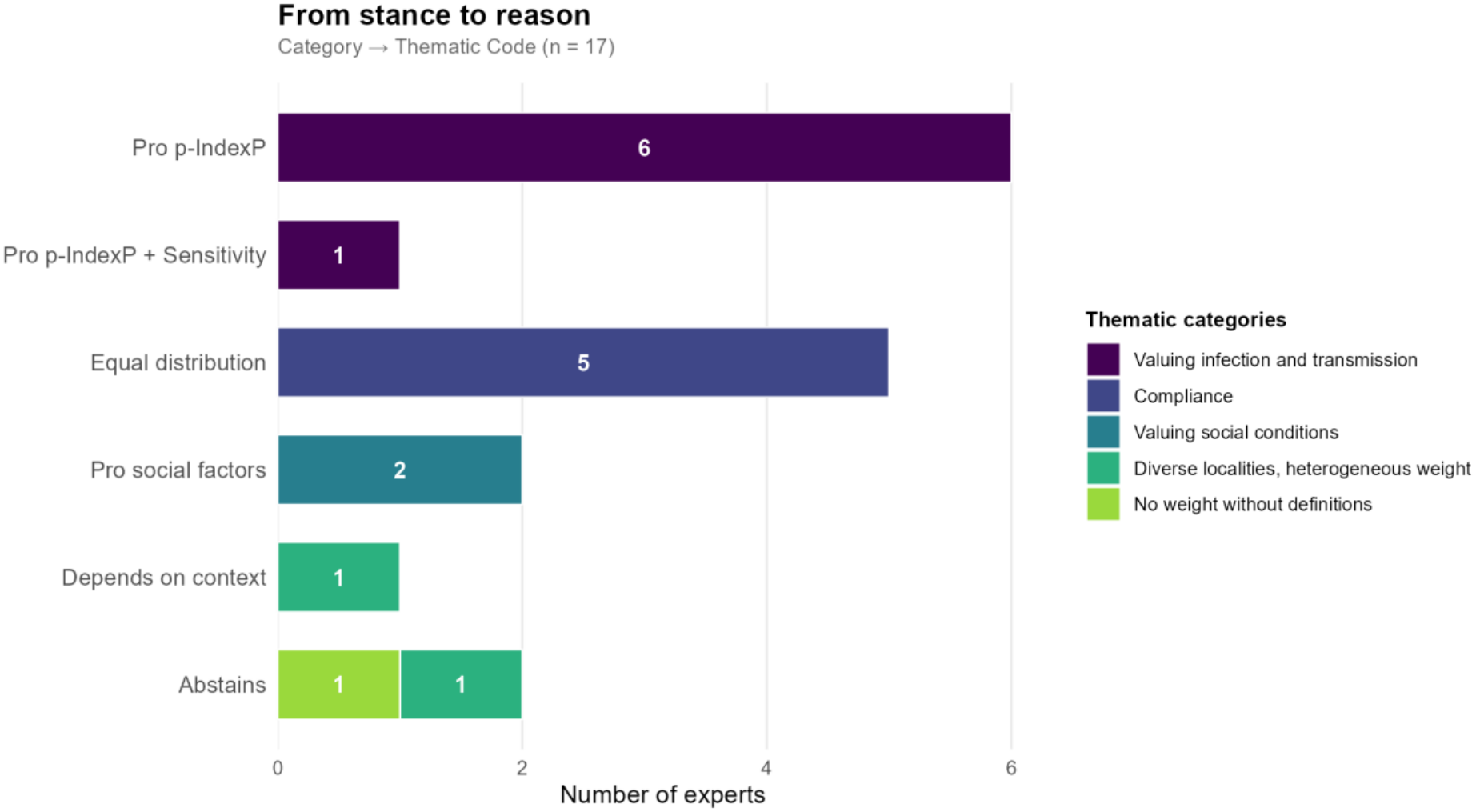
Expert committee assessment of the AVI weighting strategies. The figure shows the weighting strategies proposed by the committee of experts, the number of experts who chose each one, and the response trends provided by the experts for selecting that weighting strategy.

Regarding the weighting scheme, it is observed that the pro-p-Index P weighting and the equal-weighting approach were strategies that garnered the greatest consensus, based on thematic categories such as valuing infection and transmission and compliance, respectively.

**S9 Fig.**
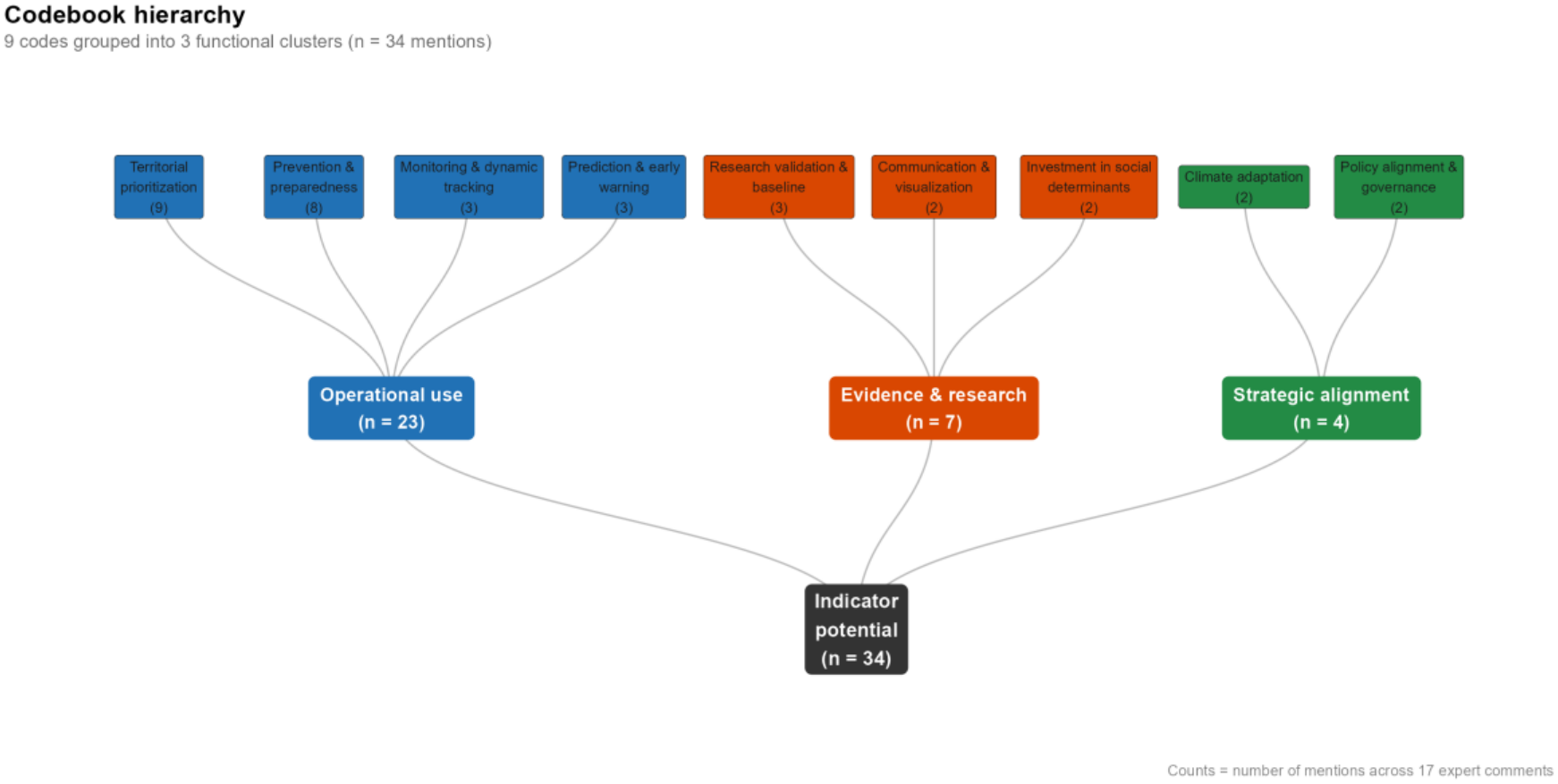
Expert committee assessment of the AVI potential uses. The figure shows the clusters of opinions regarding the uses and implementation strategies proposed by the committee of experts.

**Table S2.**
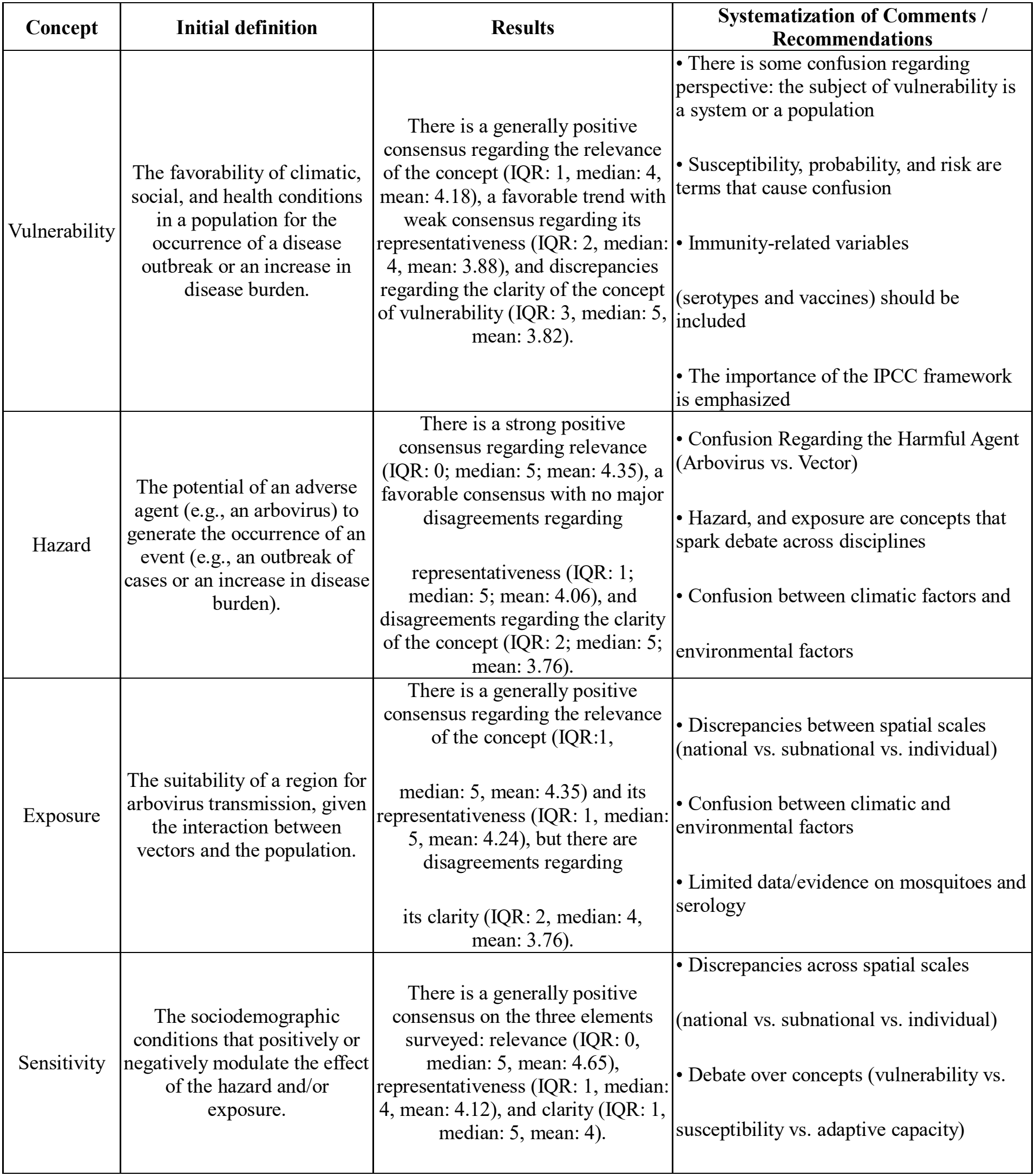
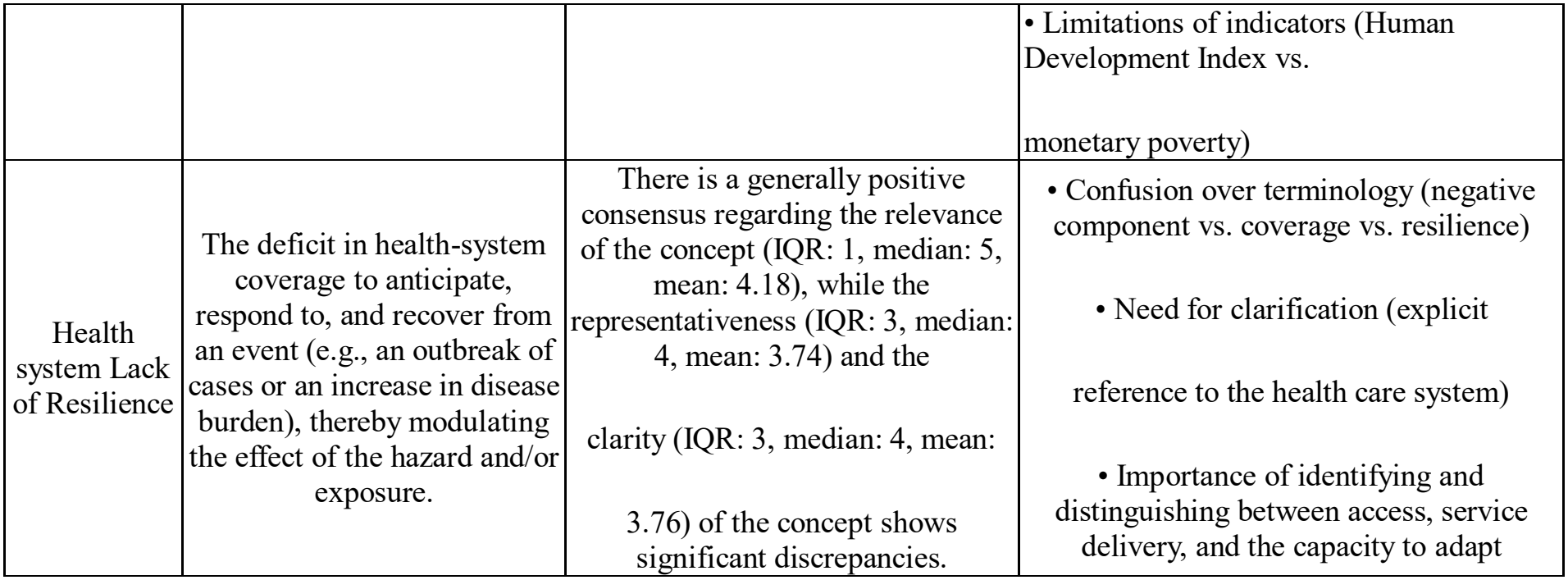
Expert discrepancies and suggestions regarding the AVI framework and components. The table presents the initial definitions employed for the qualitative assessment, the results of the expert committee´s analysis and its recommendations for AVI and its components. The initial definitions were modified based on the qualitative assessment and the resulting definitions were incorporated into the manuscript.

| **Concept** | **Initial definition** | **Results** | **Systematization of Comments / Recommendations** |
|---|---|---|---|
| Vulnerability | The favorability of climatic, social, and health conditions in a population for the occurrence of a disease outbreak or an increase in disease burden. | There is a generally positive consensus regarding the relevance of the concept (IQR: 1, median: 4, mean: 4.18), a favorable trend with weak consensus regarding its representativeness (IQR: 2, median: 4, mean: 3.88), and discrepancies regarding the clarity of the concept of vulnerability (IQR: 3, median: 5, mean: 3.82). | • There is some confusion regarding perspective: the subject of vulnerability is a system or a population<br>• Susceptibility, probability, and risk are terms that cause confusion<br>• Immunity-related variables<br>(serotypes and vaccines) should be included<br>• The importance of the IPCC framework is emphasized |
| Hazard | The potential of an adverse agent (e.g., an arbovirus) to generate the occurrence of an event (e.g., an outbreak of cases or an increase in disease burden). | There is a strong positive consensus regarding relevance (IQR: 0; median: 5; mean: 4.35), a favorable consensus with no major disagreements regarding<br>representativeness (IQR: 1; median: 5; mean: 4.06), and disagreements regarding the clarity of the concept (IQR: 2; median: 5; mean: 3.76). | • Confusion Regarding the Harmful Agent (Arbovirus vs. Vector)<br>• Hazard, and exposure are concepts that spark debate across disciplines<br>• Confusion between climatic factors and<br>environmental factors |
| Exposure | The suitability of a region for arbovirus transmission, given the interaction between vectors and the population. | There is a generally positive consensus regarding the relevance of the concept (IQR:1,<br>median: 5, mean: 4.35) and its representativeness (IQR: 1, median: 5, mean: 4.24), but there are disagreements regarding<br>its clarity (IQR: 2, median: 4, mean: 3.76). | • Discrepancies between spatial scales (national vs. subnational vs. individual)<br>• Confusion between climatic and environmental factors<br>• Limited data/evidence on mosquitoes and serology |
| Sensitivity | The sociodemographic conditions that positively or negatively modulate the effect of the hazard and/or exposure. | There is a generally positive consensus on the three elements surveyed: relevance (IQR: 0, median: 5, mean: 4.65), representativeness (IQR: 1, median: 4, mean: 4.12), and clarity (IQR: 1, median: 5, mean: 4). | • Discrepancies across spatial scales<br>(national vs. subnational vs. individual)<br>• Debate over concepts (vulnerability vs.<br>susceptibility vs. adaptive capacity)<br>• Limitations of indicators (Human Development Index vs.<br>monetary poverty) |
| Health system Lack of Resilience | The deficit in health-system coverage to anticipate, respond to, and recover from an event (e.g., an outbreak of cases or an increase in disease burden), thereby modulating the effect of the hazard and/or exposure. | There is a generally positive consensus regarding the relevance of the concept (IQR: 1, median: 5, mean: 4.18), while the representativeness (IQR: 3, median: 4, mean: 3.74) and the<br>clarity (IQR: 3, median: 4, mean:<br>3.76) of the concept shows significant discrepancies. | • Confusion over terminology (negative component vs. coverage vs. resilience)<br>• Need for clarification (explicit<br>reference to the health care system)<br>• Importance of identifying and distinguishing between access, service delivery, and the capacity to adapt |

## Notes

### Competing Interest Statement

The authors have declared no competing interest.

### Author Declarations

This study is classified as "research without risk" under Article 11 of Resolution 8430 of 1993 of the Colombian Ministry of Health

## References

1. IPCC. AR4 Climate Change 2007: Impacts, Adaptation, and Vulnerability [Internet]. 2007 [cited 2026 Mar 11]. Available from: https://www.ipcc.ch/report/ar4/wg2/

2. IPCC. AR5 Climate Change 2014: Impacts, Adaptation, and Vulnerability [Internet]. 2014 [cited 2026 Mar 11]. Available from: https://www.ipcc.ch/report/ar5/wg2/

3. European Commission. Joint Research Centre. INFORM Climate Change Risk Index: concept and methodology. [Internet]. LU: Publications Office; 2022 [cited 2026 Mar 11]. Available from: https://data.europa.eu/doi/10.2760/822072 doi:10.2760/822072

4. Estoque RC, Ishtiaque A, Parajuli J, Athukorala D, Rabby YW, Ooba M. Has the IPCC’s revised vulnerability concept been well adopted? Ambio. 2023 Feb;52(2):376–89. doi:10.1007/s13280-022-01806-z

5. Pörtner HO, Roberts DC, Tignor MMB, Poloczanska ES, Mintenbeck K, Alegría A, et al., editors. Climate Change 2022: Impacts, Adaptation and Vulnerability. Contribution of Working Group II to the Sixth Assessment Report of the Intergovernmental Panel on Climate Change. 2022.

6. United Nations Office for Disaster Risk Reduction. Sendai Framework Terminology on Disaster Risk Reduction [Internet]. United Nations Office for Disaster Risk Reduction (UNDRR); 2017 [cited 2026 Nov 5]. Available from: https://www.undrr.org/drr-glossary/terminology

7. Wilcox BA, Gubler DJ. Disease ecology and the global emergence of zoonotic pathogens. Environ Health Prev Med. 2005 Sep 1;10(5):263–72. doi:10.1007/BF02897701

8. Carvalho RL, Anjos D, Harmange C, Pinter A, Faust C, Streicker D, et al. Unpacking the risks of zoonotic and vector-borne pathogen transmission to humans in the context of environmental change. One Earth. 2025 Aug;8(8):101348. doi:10.1016/j.oneear.2025.101348

9. Wong JM, Adams LE, Durbin AP, Muñoz-Jordán JL, Poehling KA, Sánchez-González LM, et al. Dengue: A Growing Problem With New Interventions. Pediatrics. 2022 Jun 1;149(6):e2021055522. doi:10.1542/peds.2021-055522 PubMed PMID: 35543085.

10. Casals J. Arboviruses: Incorporation in a General System of Virus Classification. In: Comparative Virology [Internet]. Elsevier; 1971 [cited 2026 Oct 13]. p. 307–33. Available from: https://linkinghub.elsevier.com/retrieve/pii/B9780124702608500142 doi:10.1016/B978-0-12-470260-8.50014-2

11. Carreto C, Gutiérrez-Romero R, Rodríguez T. Climate-driven mosquito-borne viral suitability index: measuring risk transmission of dengue, chikungunya and Zika in Mexico. Int J Health Geogr. 2022 Oct 27;21(1):15. doi:10.1186/s12942-022-00317-0

12. INS, Rodriguez Reyes AJ, Chaparro Rodriguez YC, Castillo Morales RM. Informe de Evento Dengue 2024 [Internet]. Instituto Nacional de Salud; 2025 [cited 2026 Feb 17]. Available from: https://www.ins.gov.co/buscador-eventos/Informesdeevento/DENGUE%20INFORME%20DE%20EVENTO%202024.pdf

13. de Sousa SC, Carneiro M, Eiras ÁE, Bezerra JMT, Barbosa DS. Factors associated with the occurrence of dengue epidemics in Brazil: a systematic review. Rev Panam Salud Publica Pan Am J Public Health. 2021;45:e84. doi:10.26633/RPSP.2021.84 PubMed PMID: 34377143; PubMed Central PMCID: PMC8344382.

14. Romanello M, Walawender M, Hsu SC, Moskeland A, Palmeiro-Silva Y, Scamman D, et al. The 2024 report of the Lancet Countdown on health and climate change: facing record-breaking threats from delayed action. Lancet. 2024 Nov 9;404(10465):1847–96. doi:10.1016/S0140-6736(24)01822-1 PubMed PMID: 39488222; PubMed Central PMCID: PMC7616816.

15. Ordoñez-Sierra G, Sarmiento-Senior D, Jaramillo Gomez JF, Giraldo P, Porras Ramírez A, Olano VA. Multilevel analysis of social, climatic and entomological factors that influenced dengue occurrence in three municipalities in Colombia. One Health. 2021 Jun;12:100234. doi:10.1016/j.onehlt.2021.100234 PubMed PMID: 33855157; PubMed Central PMCID: PMC8025047.

16. Tozan Y, Sjödin H, Muñoz ÁG, Rocklöv J. Transmission dynamics of dengue and chikungunya in a changing climate: do we understand the eco-evolutionary response? Expert Rev Anti Infect Ther. 2020 Dec;18(12):1187–93. doi:10.1080/14787210.2020.1794814 PubMed PMID: 32741233.

17. Lee JS, Carabali M, Lim JK, Herrera VM, Park IY, Villar L, et al. Early warning signal for dengue outbreaks and identification of high risk areas for dengue fever in Colombia using climate and non-climate datasets. BMC Infect Dis. 2017 Jul 10;17(1):480. doi:10.1186/s12879-017-2577-4 PubMed PMID: 28693483; PubMed Central PMCID: PMC5504639.

18. Hartinger SM, Palmeiro-Silva YK, Llerena-Cayo C, Blanco-Villafuerte L, Escobar LE, Diaz A, et al. The 2023 Latin America report of the Lancet Countdown on health and climate change: the imperative for health-centred climate-resilient development. Lancet Reg Health – Am. 2024 May 1;33. doi:10.1016/j.lana.2024.100746

19. García Ayala R, Estrugo A. Assessing the Effects of Climate and Socioeconomic Factors on Vulnerability to Vector-Borne Diseases in Latin America [Internet]. Inter-American Development Bank; 2014 Jul [cited 2026 Oct 13]. Available from: https://publications.iadb.org/en/assessing-effects-climate-and-socioeconomic-factors-vulnerability-vector-borne-diseases-latin doi:10.18235/0011647

20. Moreno-López S, Pérez-Herrera LC, Peñaranda A. Designing a multidimensional vulnerability index for supervising dengue cases from 2015 to 2020 in a low/middle-income country: A spatial principal component analysis. PLoS Negl Trop Dis. 2025 Oct 7;19(10):e0013556. doi:10.1371/journal.pntd.0013556

21. Ministerio de Salud y Protección Social - Dirección de Epidemiología y Demografía. Vulnerabilidad de los municipios de Colombia para trasmisión de arbovirosis por los mosquitos del género Aedes [Internet]. 2025 [cited 2026 Oct 1]. Available from: https://www.minsalud.gov.co/sites/rid/Lists/BibliotecaDigital/RIDE/VS/ED/PSP/vulnerabilidad-trasmision-arbovirosis-mosquitos-aedes.pdf

22. OECD, European Union, Joint Research Centre - European Commission. Handbook on Constructing Composite Indicators: Methodology and User Guide [Internet]. OECD; 2008 [cited 2024 Feb 19]. Available from: https://www.oecd-ilibrary.org/economics/handbook-on-constructing-composite-indicators-methodology-and-user-guide_9789264043466-en doi:10.1787/9789264043466-en

23. Braun V, Clarke V. Using thematic analysis in psychology. Qual Res Psychol. 2006 Jan;3(2):77–101. doi:10.1191/1478088706qp063oa

24. Perez-Guzman PN, Carlos Junior Alcantara L, Obolski U, De Lima MM, Ashley EA, Smithuis F, et al. Measuring Mosquito-borne Viral Suitability in Myanmar and Implications for Local Zika Virus Transmission. PLoS Curr. 2018. doi:10.1371/currents.outbreaks.7a6c64436a3085ebba37e5329ba169e6

25. Obolski U, Perez PN, Villabona-Arenas CJ, Thézé J, Faria NR, Lourenço J. MVSE : An R- package that estimates a climate-driven mosquito-borne viral suitability index. Poisot T, editor. Methods Ecol Evol. 2019 Aug;10(8):1357–70. doi:10.1111/2041-210X.13205

26. Gutierrez-Barbosa H, Medina-Moreno S, Zapata JC, Chua JV. Dengue Infections in Colombia: Epidemiological Trends of a Hyperendemic Country. Trop Med Infect Dis. 2020 Oct 3;5(4):156. doi:10.3390/tropicalmed5040156

27. Mohamadi E, Jafarzadeh J, Mohamadi F, Mostafavi H, Bakhtiari A, Moradi G, et al. Understanding the social determinants of Aedes-borne diseases in Iran: A qualitative exploration of challenges and policy solutions. Giné-March A, editor. PLoS Negl Trop Dis. 2025 Dec 22;19(12):e0013850. doi:10.1371/journal.pntd.0013850

28. Mulligan K, Dixon J, Joanna Sinn CL, Elliott SJ. Is dengue a disease of poverty? A systematic review. Pathog Glob Health. 2015 Feb;109(1):10–8. doi:10.1179/2047773214Y.0000000168

29. Ebi KL, Nealon J. Dengue in a changing climate. Environ Res. 2016 Nov;151:115–23. doi:10.1016/j.envres.2016.07.026

30. Rohat G, Monaghan A, Hayden MH, Ryan SJ, Charrière E, Wilhelmi O. Intersecting vulnerabilities: climatic and demographic contributions to future population exposure to Aedes-borne viruses in the United States. Environ Res Lett ERL Web Site. 2020 Aug;15(8):084046. doi:10.1088/1748-9326/ab9141 PubMed PMID: 38585625; PubMed Central PMCID: PMC10997346.

31. De Sousa SC, Carneiro M, Eiras ÁE, Bezerra JMT, Barbosa DS. Factors associated with the occurrence of dengue epidemics in Brazil: a systematic review. Rev Panam Salud Pública. 2021 Aug 6;45:1. doi:10.26633/RPSP.2021.84

32. World Bank. Gini Index [Internet]. 2025. Available from: https://data.worldbank.org/indicator/SI.POV.GINI

33. World Bank. Multidimensional Poverty Measure, headcount ratio (% of population) [Internet]. 2026. Available from: https://data360.worldbank.org/en/indicator/WB_MPM_HEADCOUNT

34. DANE. Encuesta Nacional de Calidad de Vida (ECV) [Internet]. 2025. Available from: https://www.dane.gov.co/index.php/estadisticas-por-tema/pobreza-y-condiciones-de-vida/calidad-de-vida-ecv

35. World Health Organization. UHC service coverage sub-index on infectious diseases [Internet]. 2023. Available from: https://www.who.int/data/gho/data/indicators/indicator-details/GHO/uhc-sci-components-infectious-diseases

36. Instituto Nacional de Salud. Cuando la muerte es evitable [Internet]. 2023 [cited 2026 May 1]. Available from: https://www.ins.gov.co/Direcciones/ONS/Informes/15.%20Cuando%20la%20muerte%20es%20evitable.pdf

37. Cade BS, Noon BR. A gentle introduction to quantile regression for ecologists. Front Ecol Environ. 2003;1(8):412–20. doi:10.1890/1540-9295(2003)001[0412:AGITQR]2.0.CO;2

38. Brady OJ, Smith DL, Scott TW, Hay SI. Dengue disease outbreak definitions are implicitly variable. Epidemics. 2015 Jun;11:92–102. doi:10.1016/j.epidem.2015.03.002

39. Fasiolo M, Wood SN, Zaffran M, Nedellec R, Goude Y. Fast Calibrated Additive Quantile Regression. J Am Stat Assoc. 2021 Jul 3;116(535):1402–12. doi:10.1080/01621459.2020.1725521

40. Moreno-López S, Pérez-Herrera LC, Peñaranda A. Designing a multidimensional vulnerability index for supervising dengue cases from 2015 to 2020 in a low/middle-income country: A spatial principal component analysis. Mang’era C, editor. PLoS Negl Trop Dis. 2025 Oct 7;19(10):e0013556. doi:10.1371/journal.pntd.0013556

41. Gutierrez-Barbosa H, Medina-Moreno S, Zapata JC, Chua JV. Dengue Infections in Colombia: Epidemiological Trends of a Hyperendemic Country. Trop Med Infect Dis. 2020 Oct 3;5(4):156. doi:10.3390/tropicalmed5040156

42. Nakase T, Giovanetti M, Obolski U, Lourenço J. Global transmission suitability maps for dengue virus transmitted by Aedes aegypti from 1981 to 2019. Sci Data. 2023 May 12;10(1):275. doi:10.1038/s41597-023-02170-7

